# Brain Structural Phenotype-based Stratified Normative Modeling for Individualized Brain Assessment

**DOI:** 10.64898/2026.12.06.26368707

**Authors:** Zhizheng Zhuo, Jiajia Zhu, Peiyu Huang, Li Chai, Peng Gao, Mingze Xu, Renlong Zhang, Bingjie Lin, Jiajia Wang, Tiantian Hua, Lifang Liao, Xiaoyi Wu, Lu Bai, Rui Zhang, Mariam Zabihi, Ning Mao, Yunyun Duan, James H Cole, Zaixu Cui, Xi-Nian Zuo, Ning Wu, Yaou Liu, Chinese Brain Health Imaging Consortium (CHART)

**Affiliations:** Department of Radiology, Beijing Tiantan Hospital, Capital Medical University, Beijing, 100070, China; Department of Radiology, The First Affiliated Hospital of Anhui Medical University, Hefei, Anhui, 230022, China; Department of Radiology, The Second Affiliated Hospital, Zhejiang University School of Medicine, Hangzhou, Zhejiang, 310009, China; State Key Laboratory of Cognitive Neuroscience and Learning, Beijing Normal University, Beijing, 100875, China; Center for MRI Research, Academy for Advanced Interdisciplinary Studies, Peking University, Beijing 100871, China; Institute of Research and Clinical Innovations, Neusoft Medical Systems, Beijing, China; Department of Psychiatry and Psychotherapy, University Hospital Tübingen, Tübingen, Germany; Department of Radiology, Yantai Yuhuangding Hospital, Qingdao University, Yantai, Shandong, 264000, China; China National Clinical Research Center for Neurological Diseases, Beijing, 100070, China; Centre for Medical Image Computing, University College London, London, WC1E 6BT, UK; Chinese Institute for Brain Research, Beijing, 102206, China; Department of Medical Imaging Technology, School of Medical Technology, Capital Medical University, No. 4 Dadong Road, Shunyi District, Beijing 101300, China; Stroke Research Group, Department of Clinical Neurosciences, University of Cambridge, R3 Box 83, Cambridge Biomedical Campus, Cambridge CB2 0QQ, United Kingdom

**Author notes:** Primary corresponding author: Yaou Liu, MD, PhD., Department of Radiology, Beijing Tiantan Hospital, Capital Medical University, No. 119, West Southern 4th Ring Road, Fengtai District, Beijing, 100070, China. Zhizheng Zhuo, Jiajia Zhu, Peiyu Huang, Li Chai and Peng Gao are co-first authors who contributed equally to this work. Xi-Nian Zuo, Ning Wu, Yaou Liu are co-senior authors who contributed equally to this work.

## Abstract

Population-averaged norms overlook intrinsic structural heterogeneity in healthy populations, limiting the precision of individualized neuroimaging quantification. Here, using a large-scale healthy cohort (n=29,571), we identified four brain structural subtypes stratified by individualized structural deviations. These subtypes exhibited divergent lifespan developmental and ageing trajectories. Subtype-stratified norms outperformed population-averaged norms, enabling sensitive and early detection of subtle and focal neurodegeneration in simulated data and 25 brain disorders in both cross-sectional and longitudinal datasets, significantly reducing both the false-positive and false-negative rates, and improving a subset of diagnostic, association, and prognostic tasks. The four-subtype structure replicated in an independent prospective multicenter cohort (n=850) and in UK Biobank (n=40,209). Our stratified framework enhances individualized brain structural quantification, providing a refined translational tool for precise brain health assessment.

## Introduction

Early detection and accurate characterization of brain abnormalities are critical for the diagnosis and management of neurological and psychiatric disorders^1,2^. A promising framework for precise detection and evaluation of brain pathology is measuring the individualized deviation from normative references (norms, normal populations or healthy controls [HCs])^3,4^. However, substantial interindividual heterogeneity in healthy brain structure, arising from developmental, genetic, environmental, and other factors, poses challenges for accurate individualized assessment^5–7^. Although existing normative models typically account for demographic and biological factors, such as age, sex, genetic background, and total intracranial volume (TIV), considerable structural heterogeneity may remain within the reference population^8–11^. Such heterogeneity can increase normative variance and potentially obscure subtle pathological deviations, thereby limiting the sensitivity of individualized brain abnormality detection^12^.

Stratification has been widely used in clinical research to characterize disease heterogeneity and inform individualized diagnosis, prognoses, and treatment^13–16^. However, stratification of healthy populations for normative modeling remains relatively limited. A few studies have tried to stratify healthy individuals based on key demographic variables (age, sex, education), genetic markers (APOE genotype, polygenic risk scores), and lifestyle factors (physical activity, cognitive engagement), demonstrating that stratified norms outperform unstratified models in capturing physiological brain variability^9,17–20^. For example, sex-stratified references have revealed distinct trajectories of grey matter volume (GMV) loss across the lifespan^3,4,9^, while genotype-stratified models have identified subtle structural changes in carriers of disease-risk variants that would otherwise be masked by unstratified norms^21^. In neurodegenerative diseases, such as Alzheimer’s disease, stratified models have improved the detection of preclinical amyloid and tau-related changes by accounting for age and APOE status, enabling earlier identification of at-risk individuals^22,23^. Despite these advances, critical gaps remain: most current stratification strategies rely on a limited set of variables, failing to extract the intrinsic nature of brain structural phenotypes that result from the complex interplay of genetic, environmental, and epigenetic factors^24–26^. In addition, the lack of standardized stratification criteria by various demographic, genetic or environmental factors across studies limits comparability and reproducibility. Therefore, extracting the intrinsic nature of the brain structural phenotypes independent of demographic, genetic and lifestyle factors is essential to stratifying healthy populations, which not only enhances the accuracy of characterizing physiological brain development and ageing, but also holds potential for improving the detection sensitivity of pathological changes and reducing false-negative rates in diverse brain disorders. However, phenotype-based stratification has not previously been used to build normative references at this scale, nor evaluated across a wide range of brain disorders within a single framework. Whether norms stratified by brain structural phenotypes can more accurately quantify individual brain abnormalities than conventional population-averaged norms remains unclear.

Here, we developed a brain structural phenotype-based stratified normative modeling framework to improve individualized quantification of brain abnormalities. Using a large neuroimaging dataset of healthy individuals, we first identified structural subtypes based on deviations from overall-population norms and subsequently constructed subtype-stratified norms. We hypothesized that subtype-stratified norms would provide more accurate quantification of individual brain structural abnormalities than overall-population norms. To test this hypothesis, we systematically evaluated the framework using simulated neurodegeneration and examined its clinical utility across a broad range of neurological and psychiatric disorders. We further assessed the generalizability of the framework using independent prospective and UK Biobank datasets and explored the genetic correlates of the identified structural subtypes.

## Results

### Overview of study design

This study aimed to develop subtype-stratified brain norms to improve individualized assessment of brain structural abnormalities (**Figure 1**). Using neuroimaging data from 29,571 HCs (Chinese Brain Health Imaging Consortium [CHART]), we first identified distinct brain structural subtypes based on individual deviations from overall-population norms. We then constructed subtype-stratified norms to quantify individual brain structural deviations. To evaluate their quantification accuracy, we simulated neurodegeneration and compared the performance of subtype-stratified and overall-population norms in detecting brain atrophy. Next, we applied the subtype-stratified norms to 5,531 patients across 19 brain disorders to assess their utility for detecting pathological alterations, differential diagnosis, clinical association, and prognostic prediction. We further validated the framework in an independent population from the UK Biobank, comprising 40,209 HCs and 1,426 patients across nine brain disorders, three of which overlapped with the primary clinical dataset. Finally, we developed a Brain Health Report agent to facilitate individualized brain health assessment.

**Figure 1.**
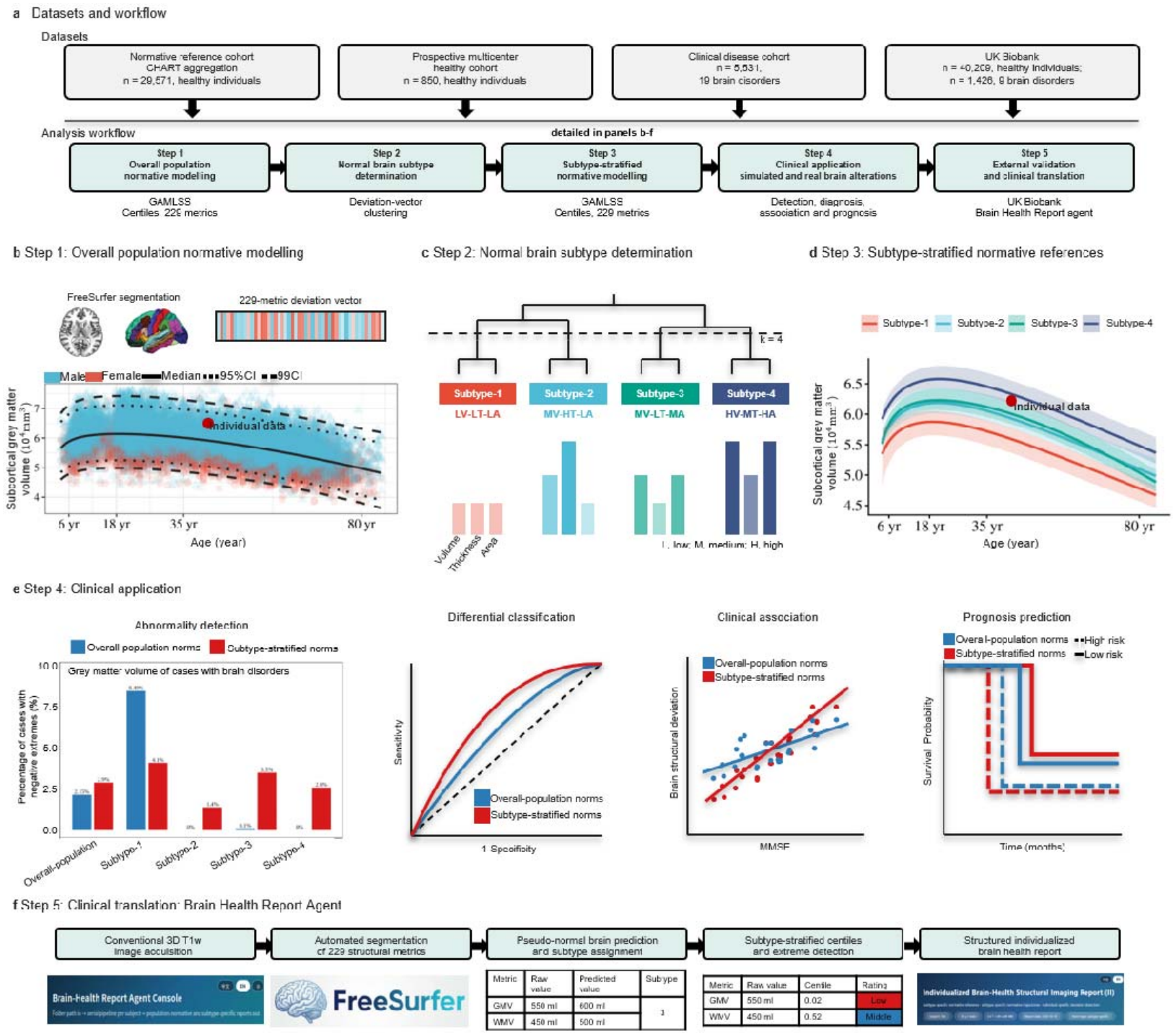
Subtype-stratified normative references of human brain structure, from construction to clinical translation. **a,** Datasets: a normative reference cohort aggregated across the CHART consortium (n = 29,571 healthy individuals), a prospective multicenter cohort of healthy volunteers (n = 850), clinical cohorts spanning 19 brain disorders (n = 5,531) and an independent UK Biobank validation sample (n = 40,209 healthy individuals; n = 1,426 patients). **b,** Step 1, overall-population normative modelling: generalized additive models for location, scale and shape (GAMLSS) centile curves fitted to 229 FreeSurfer-derived structural metrics across the lifespan; each individual is summarized as a 229-dimensional deviation vector from centile expectations. **c,** Step 2, normal-brain subtype determination: hierarchical clustering of deviation vectors identifies four structural subtypes characterized by joint low/medium/high deviations in volume, cortical thickness and surface area. **d,** Step 3, stratified norms: centile curves are rebuilt within each subtype, and an individual’s centile position is evaluated against the subtype-stratified reference. **e,** Step 4, clinical application: apply to simulated degenerated brains and brain disorders for abnormality detection, differential diagnosis, clinical association and prognostic prediction. **f,** Step 5, clinical translation: the Brain Health Report Agent converts a three-dimensional T1-weighted scan into automated segmentation of 229 metrics, pseudo-normal prediction with subtype assignment, subtype-stratified centiles with extreme-deviation flags and a structured individualized brain-health report.

This study was approved by the ethics committees of Beijing Tiantan Hospital, Capital Medical University, Beijing, China (KY-2019-050-02, KY-2019-140-02, KY2024-221-02 and KY2025-203-03; Clinical Trial Number: NCT06643858). The participants or their guardians provided written informed consent. A subset of participants received compensation for their time and effort, as detailed during the informed consent process. Ethical approval for the UK Biobank was granted by the North West Multi-Centre Research Ethics Committee (reference 11/NW/03820). This study used the UKB resource under application number 95829.

### Stratification of healthy individuals by deviations from overall-population norms

To stratify HCs, we first calculated the individualized brain structural deviations (centile scores) based on overall-population norms (updated from our previous work by Generalized Additive Models for Location, Scale and Shape [GAMLSS]^4^, 29,571 HCs [**Extended data Figure 1**]). These included 229 brain structural metrics (9 global [GMV, subcortical GMV (sGMV), mean cortical thickness, total surface area, white matter volume (WMV), ventricular volume, cerebellar volume, brainstem volume and TIV] and 220 regional metrics involving 16 subcortical volume metrics and 204 cortical metrics [volume, thickness and area] based on Desikan-Killiany parcellations (comparisons with DU15NET, Brainnetome and Glasser parcellations in **Extended data Figure 2**). Such deviations are independent of age, sex and site, and form an individualized feature vector for each participant. Hierarchical clustering (comparisons with K-Means clustering and other metrics including raw metrics, Z-scores and centiles based on TIV-adjusted norms were provided in **Extended data Figure 2**) was adopted for clustering HCs (**Figure 2a**). Four brain structural clusters were determined, named Subtype-1 (characterized by low-level volume [cortical and subcortical volumes], low-level thickness [cortical thickness] and low-level area [surface area] [LV-LT-LA], n=9,104/29,571 [30.79%]), Subtype-2 (characterized by medium-level volume, high-level thickness and low-level area [MV-HT-LA], n=6,438/29,571 [21.77%]), Subtype-3 (characterized by medium-level volume, low-level thickness and medium-level area [MV-LT-MA], n=8,687/29,571 [29.38%]), Subtype-4 (characterized by high-level volume, medium-level thickness and high-level area [HV-MT-HA], n=5,342/29,571 [18.06%]), by deviations from the overall-population norms (details of the brain structural deviations were compared and summarized in **Figure 2b**).

**Figure 2.**
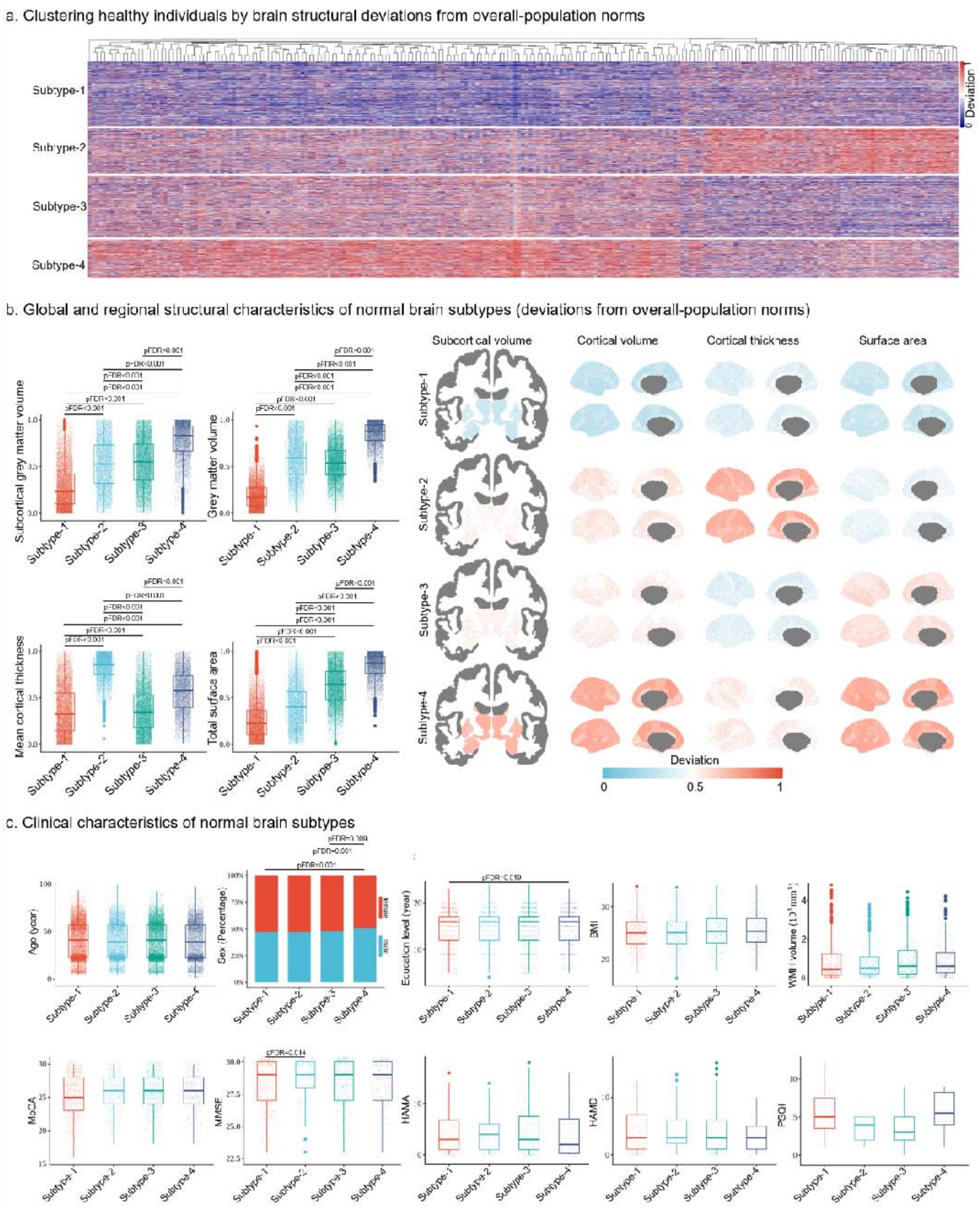
Four intrinsic normal brain structural subtypes in the healthy population. **a**, Unsupervised stratification of 29,571 healthy controls (HCs; 112 centres across 34 provinces in China; age range 4-85 years). For each participant, individualized structural deviations (centile scores against the overall-population normative reference) were computed for 229 brain structural metrics (9 global and 220 regional metrics based on the Desikan-Killiany atlas) and clustered by hierarchical clustering. The dendrogram (top) and heatmap (rows, HCs; columns, metrics) show the resulting four clusters. **b**, Global and regional structural characteristics of the four subtypes (deviations from the overall-population norms). Left, distributions of deviations for the four main global metrics (subcortical grey matter volume, cortical grey matter volume, mean cortical thickness, total surface area) in Subtype-1 (n = 9,104; 30.79%), Subtype-2 (n = 6,438; 21.77%), Subtype-3 (n = 8,687; 29.38%) and Subtype-4 (n = 5,342; 18.06%). Right, mean deviation maps of subcortical volume (coronal slices) and cortical volume, cortical thickness and surface area (surface renderings, lateral and medial views) for each subtype; colour scale, normalized deviation (0-1). **c**, Clinical and demographic characteristics of the normal brain subtypes: age, sex, years of education, body mass index (BMI), T2 white-matter hyperintensity (WMH) volume, Montreal Cognitive Assessment (MoCA), Mini-Mental State Examination (MMSE), Hamilton Anxiety Scale (HAMA), Hamilton Depression Scale (HAMD) and Pittsburgh Sleep Quality Index (PSQI). Box plots show the median (centre line), interquartile range (box) and 1.5 times the interquartile range (whiskers); individual participants are overlaid as points. All p values were corrected for multiple comparisons by the false discovery rate (FDR) across the related variables and the four subtypes (pFDR).

Characteristics of the brain structural subtypes on demographic characteristics (age and sex etc.), clinical scores (cognition, emotion and sleep-quality assessments) and available lesion burdens (T2-hyperintensity volumes) were compared (**Figure 2c**). Statistical p values were corrected by the Benjamini-Hochberg false discovery rate (FDR) across all related variables and brain structural subtypes. Subtype-1, Subtype-2 and Subtype-3 had higher female ratios (53.2%, 53.2% and 51.9%, respectively) than Subtype-4 (49.5%, pFDR=0.001, 0.001, 0.009 respectively) (**Figure 2c**). Subtype-4 and Subtype-2 showed slightly higher education level and Mini-Mental State Examination (MMSE) score than Subtype-1 (pFDR=0.019 and pFDR=0.014, respectively). No differences among brain structural subtypes were observed on age, lesion burden or other clinical variables (e.g., body mass index [BMI] and emotion). These findings were reproduced in a multicenter prospective healthy dataset (n=850, **Extended data Figure 3**).

### Construction of subtype-stratified brain structural norms

To construct the subtype-stratified norms, we refitted the GAMLSS models (details described in our previous work^4^) for the above 229 brain structural metrics using the HCs belonging to each subtype. Finally, we obtained five kinds of brain structural norms for each metric, including one overall-population norm and four subtype-stratified norms named Subtype-1, Subtype-2, Subtype-3 and Subtype-4 norms.

The lifespan trajectories based on the overall-population were consistent with our previous findings^4^ (**Extended data Figure 4**). Compared to the overall-population lifespan trajectories, all four subtype trajectories showed similar developmental and ageing patterns across the lifespan, while the magnitudes of median trajectories were different (**Figure 3a**). Subtype-1 showed low volume, low cortical thickness and low surface area; Subtype-2 showed medium volume, high cortical thickness and low surface area; Subtype-3 showed medium volume, low cortical thickness and medium surface area; Subtype-4 showed high volume, medium cortical thickness and high surface area across the lifespan trajectories. More details on the development and ageing trajectories could be found in **Extended data Results** and **Extended data Figure 4**.

**Figure 3.**
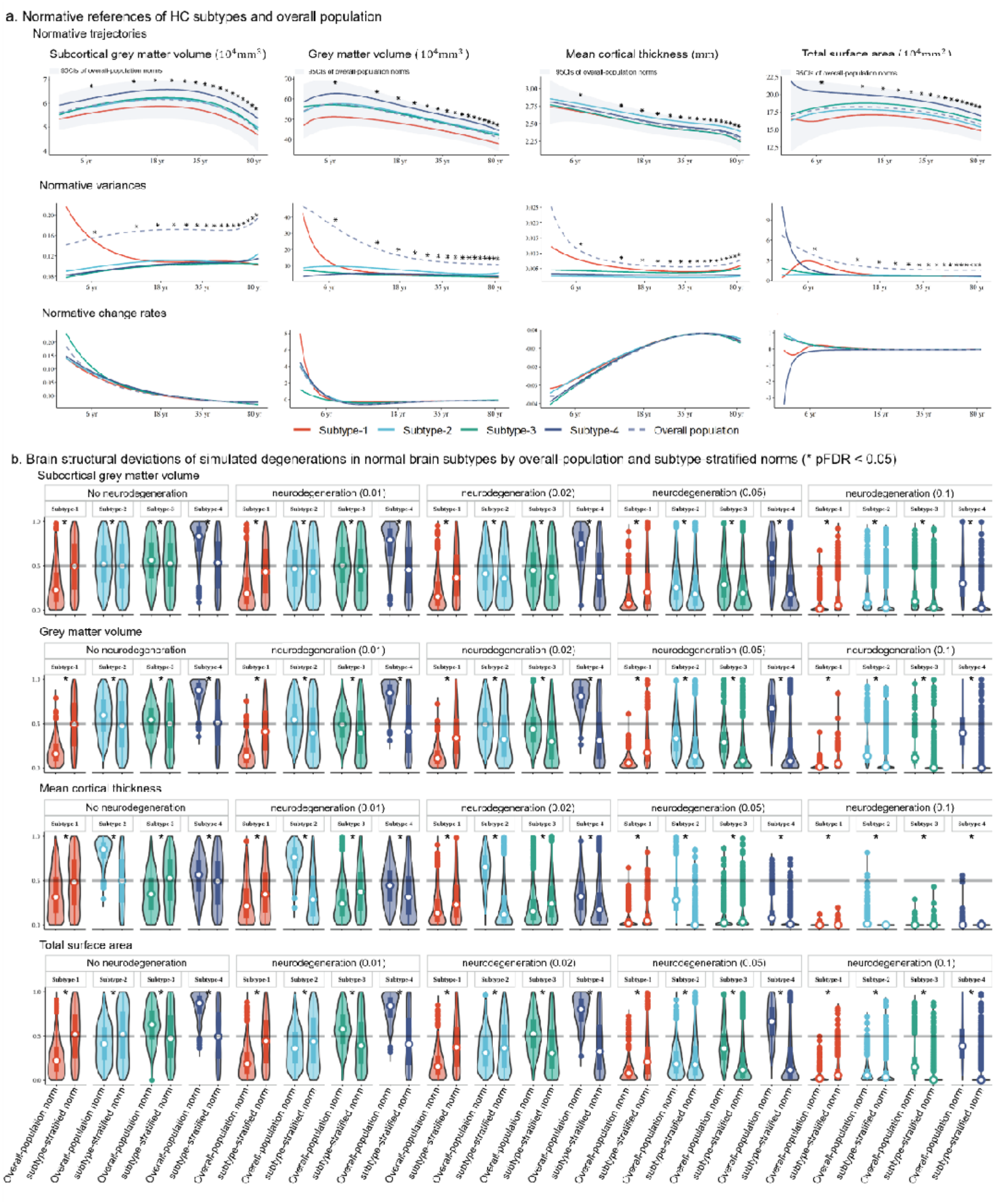
Subtype-stratified norms and their lifespan, and their superiority against overall-population by simulated neurodegenerations. **a**, Normative references of the HC (normal brain) subtypes and the overall population. Normative trajectories (top), normative variances (middle) and normative rates of growth (bottom) across the lifespan for four global metrics (subcortical grey matter volume, grey matter volume, mean cortical thickness, total surface area), fitted by generalized additive models for location, scale and shape (GAMLSS) for the overall population (dashed lines) and for Subtype-1 (red), Subtype-2 (green), Subtype-3 (cyan) and Subtype-4 (blue). All four subtype references exhibited smaller variance than the overall-population reference across the lifespan; growth rates diverged in childhood and older adulthood but were consistent in mid-adulthood. * indicates the between-group difference of the structural measures across the lifespan (an interval, 5 years, non-parametric bootstrapping with 1,000 resamples) by ANOVA and survived the false discovery rate correction (pFDR < 0.05). **b**, Deviations of simulated neurodegenerations in subtypes quantified by subtype-stratified and overall-population norms. Simulated brain atrophy was applied to 228 brain structural metrics (ventricular volume excluded) in age-, sex- and site-stratified HC samples (n = 1,000 per subtype), at neurodegeneration rates from 0 (no degeneration) to 0.1. Violin plots show the distributions of deviations for four global metrics (rows: subcortical grey matter volume, grey matter volume, mean cortical thickness, total surface area) at neurodegeneration rates of 0, 0.01, 0.02, 0.05 and 0.1 (columns) for each subtype, computed against the subtype-stratified and overall-population norms. Asterisks indicate significant differences between the two references (paired two-sided Student’s t-test; * false discovery rate corrected, pFDR < 0.05).

The normative variance and change rate across the lifespan trajectories in the overall-population and the four subtypes were generated and compared in **Figure 3a**. All four subtypes had significantly smaller variances in all brain structural metrics compared to the overall-population norms across the lifespan trajectories. These findings were further supported by the comparisons with randomly assigned subtypes and TIV-stratified norms (**Extended data Figure 4**).

Additionally, we revealed the potential molecular and genetic factors underlying the four brain structural subtypes, using neuromaps (https://github.com/netneurolab/neuromaps) in the primary cohort and a genome-wide association study (GWAS) in UK Biobank (for details, see **Extended data Methods**, **Extended data Results, Extended Data 1, Extended data Figure 5,** and **section of “*Independent validation of normal brain subtypes and stratified norms utilizing UK Biobank datasets*”**).

### Evaluation of subtype-stratified versus overall-population norms for brain atrophy quantification

Based on established four brain structural subtypes and their corresponding norms, we hypothesized that subtype-stratified norms could more accurately quantify individual brain structural alterations than overall-population norms. To test this hypothesis, we simulated varying degrees of neurodegeneration ratios across 228 structural metrics in age-, sex-, and site-stratified samples of HCs (n = 1000 for each subtype). Simulated neurodegeneration ranged from 0% to 10%, in increments of 1%. Ventricular volume was excluded because ventricular enlargement is typically associated with brain pathology (**Figure 3b**; **Extended data Figure 6**). We then compared the proportions of individuals with extreme negative or positive deviations, defined as centile scores below 0.025 or above 0.975, respectively, between the overall-population and subtype-stratified norms to assess false positive and false negative rates in non-degenerated and simulated degenerated brains (**Figure 4a, Extended data Figure 6**).

**Figure 4.**
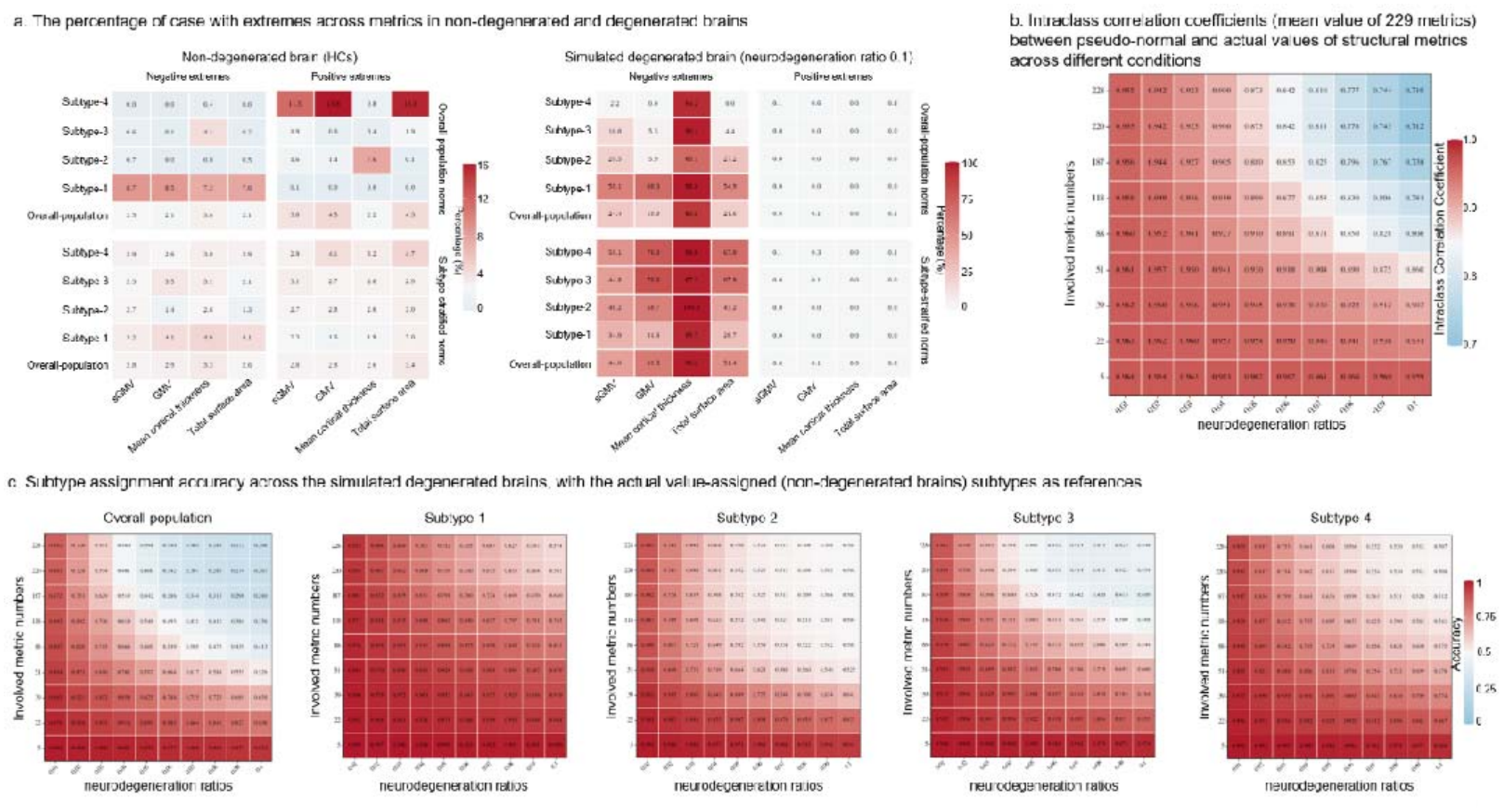
Extremes analyses of simulated neurodegeneration and pseudo-normal brain prediction. **a**, The extreme value proportions (lower < 0.025, upper >0.975) in non-degenerated brains and simulated degenerated brains. The subtype-stratified norms showed low false negative rates and false positive rates across all subtypes especially in Subtype-1 and Subtype-4. **b**, Performance of the pseudo-normal brain prediction model on reconstruction accuracy. Intraclass correlation coefficients (ICCs) between the predicted pseudo-normal values and the original (non-degeneration) values of structural metrics, across the number of affected (degenerated) metrics (5-228; columns) and neurodegeneration ratios (1%-10%; rows). Prediction was most accurate for mild and focal neurodegeneration (no more than 5% tissue loss and no more than 88 involved metrics. Colour scale, ICC. **c**, Performance of the pseudo-normal brain prediction model on assignment accuracy. Subtype assignment accuracy was evaluated against the original subtype labels of non-degenerated brains, across the number of involved (degenerated) metrics (5-228; columns) and neurodegeneration rates (1%-10%; rows), shown for overall cases, and cases in each subtype, separately. Assignment accuracy was most accurate for mild and focal neurodegeneration (no more than 5% neurodegeneration and no more than 88 involved metrics). Colour scale, accuracy.

We observed that the subtype-stratified norms could accurately quantify the deviations consistent with the simulated neurodegeneration ratios across the four subtypes (**Figure 3b**), while overall-population norms tended to overestimate the simulated neurodegeneration especially in individuals with relatively low baseline structural metrics including cortical volume, thickness and area in Subtype-1, surface area in Subtype-2, and cortical thickness in Subtype-3. Conversely, overall-population norms tended to underestimate abnormalities especially in individuals with relatively high baseline structural metrics, including cortical thickness in Subtype-2, surface area in Subtype-3, and cortical volume and surface area in Subtype-4. Notably, subtype-stratified norms were sensitive to subtle brain atrophy, even at 1% simulated neurodegeneration, whereas overall-population norms yielded more heterogeneous deviation patterns across subtypes. We observed decreased negative extreme and positive extreme ratios in these subtypes, especially for Subtype-1 and Subtype-4, indicating that both reduced the false positive and false negative rates across these subtypes and all cases (**Figure 4a**).

### Application of subtype-stratified norms to brain disorders

To apply subtype-stratified norms to patients with brain disorders, we should assign the individuals into the brain structural subtypes first and then calculate deviations by the subtype-stratified norms. To do this, we developed a framework to reconstruct each individual’s estimated healthy brain structural profile, termed the *pseudo-normal brain*, before subtype assignment. Specifically, we developed XGBoost models using 29,571 (25,571 HCs for model training and the aforementioned 4,000 neurodegeneration simulation candidates for testing) HCs to predict the expected healthy value of each structural metric (raw metric) from randomly selected subsets comprising 70% of the remaining 228 features^27^. This procedure was repeated 1,000 times for each metric, and the mean predicted value was used to reconstruct the pseudo-normal brain. We assessed the framework using simulated degenerated brains with different neurodegeneration ratios (range from 0 to 10%) and numbers of affected metrics (the ventricular volume was held constant across the neurodegeneration ratios). Reconstruction accuracy was assessed using intraclass correlation coefficients (ICCs) between predicted and original structural values, while subtype assignment accuracy was evaluated against the original subtype labels of non-degenerated brains (**Figure 4b,c** and **Extended data Figure 6**).

The reconstructed pseudo-normal brain profiles showed high agreement with the original structural metrics across simulation conditions (median ICC = 0.94, Interquartile Range [IQR] [0.87, 0.98]; **Figure 4b**). When the neurodegeneration ratio was no greater than 5% and no more than 88 structural metrics were affected, the median ICC increased to 0.98 (IQR [0.91, 1.00]). Across all simulation conditions, subtype assignment accuracies were 0.70 [0.44, 0.87], 0.83 [0.74, 0.92], 0.91 [0.88, 0.96], 0.73 [0.53, 0.87] and 0.89 [0.87, 0.95] for the overall population and Subtype 1-4, respectively. When the neurodegeneration ratio was no more than 0.05 and the involved metric number was no more than 88, these accuracies increased to 0.90 [0.82, 0.96], 0.94 [0.90, 0.97], 0.97 [0.94, 0.99], 0.90 [0.83, 0.96], 0.96 [0.93, 0.98], respectively (**Figure 4c**). These results suggest that the proposed framework can recover individual structural profiles and subtype assignments with relatively high accuracy, particularly under moderate levels of simulated neurodegeneration.

We next applied this framework to patients across 19 brain disorders to compare the structural deviations derived from subtype-stratified and overall-population norms. We examined individual deviations across structural metrics, centile Mahalanobis distance based on nine global metrics, and the proportion of regional metrics showing extreme deviations (**Figure 5a** and **Extended data Figure 7)**. We also compared the percentage of cases with negative extremes (centile < 0.025, as these brain disorders usually showed brain atrophy) between the overall-population and subtype-stratified norms for each brain disorder (**Figure 5b**). Paired Student’s t-tests were performed between the overall-population and subtype-stratified norms, with FDR-corrected p<0.05 considered statistically significant for all pairwise comparisons across brain disorders.

**Figure 5.**
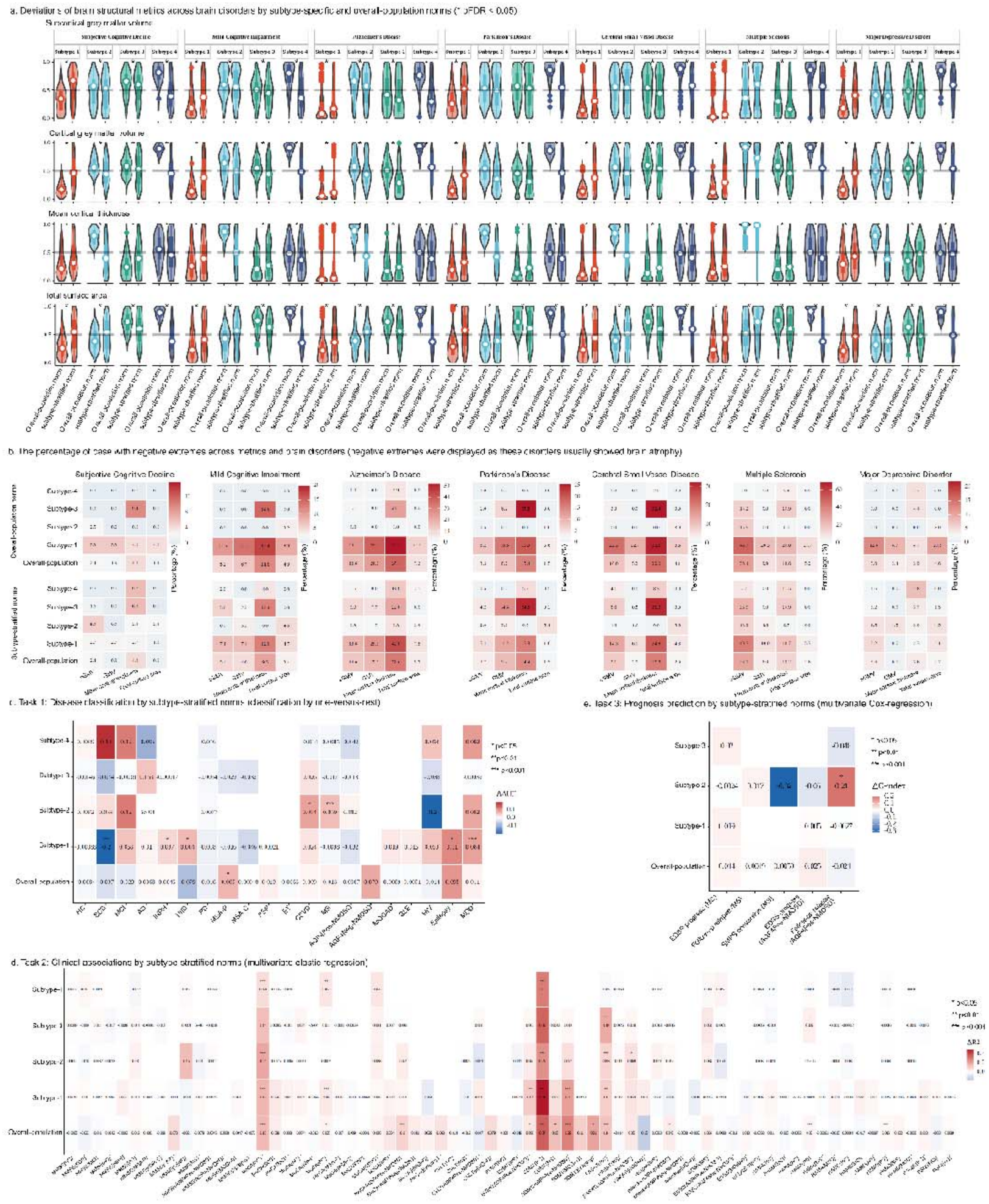
Clinical application of subtype-stratified norms across brain disorders. **a**, Deviations of brain structural metrics across brain disorders quantified by subtype-stratified and overall-population norms (representative disorders shown: subjective cognitive decline, mild cognitive impairment, Alzheimer disease, Parkinson disease, cerebral small-vessel disease, multiple sclerosis and major depressive disorder). Patients were assigned to the normal brain subtypes through their reconstructed pseudo-normal brains. Rows: global metrics (subcortical grey matter volume, cortical grey matter volume, mean cortical thickness, total surface area); columns: disorders, with Subtype-1-4 within each. Violins show subtype-specific versus overall-population deviations; * false discovery rate corrected, pFDR < 0.05 (paired two-sided Student’s t-test). **b**, cases with negative extremes across metrics and brain disorders; **c**, Task 1, disease classification by one-versus-rest comparisons using deviations from subtype-stratified or overall-population norms (XGBoost; 7:3 train-test split; majority-class downsampling), and heatmap of delta AUCs in the overall population and the four HC subtypes. **d**, Task 2, clinical association of deviations with phenotypic scores by multivariate elastic net regression (delta R^2^ [adjusted]) across disorders, subtypes and clinical measures. **e**, Task 3, prognosis prediction by multivariate Cox regression for multiple sclerosis (MS) follow-up relapse, Expanded Disability Status Scale (EDSS) progression and secondary progressive MS (SPMS) conversion, and AQP4-positive neuromyelitis optica spectrum disorder (NMOSD) follow-up relapse and EDSS progression, together with the delta C-index heatmap across the overall population and subtypes. MMSE, Mini-Mental State Examination; MoCA, Montreal Cognitive Assessment; HAMA, Hamilton Anxiety Scale; HAMD, Hamilton Depression Scale; PSQI, Pittsburgh Sleep Quality Index; CVLT, California Verbal Learning Test; BVMT, Brief Visuospatial Memory Test; SDMT, Symbol Digit Modalities Test; PASAT, Paced Auditory Serial Addition Test; UPDRS, Unified Parkinson’s Disease Rating Scale - Part III; SCD, Subjective Cognitive Decline; MCI, Mild Cognitive Impairment; AD, Alzheimer disease; iNPH, idiopathic Normal Pressure Hydrocephalus; NIID, Neuronal Intranuclear Inclusion Disease; PD, Parkinson disease, MSA-C, Multiple System Atrophy - Cerebellar type; MSA-P, Multiple System Atrophy - Parkinsonian type; PSP, Progressive Supranuclear Palsy; ET, Essential Tremor; CSVD, cerebral small-vessel disease; MOGAD, Myelin Oligodendrocyte Glycoprotein Antibody-Associated Disease; SLE, Systemic Lupus Erythematosus; HIV, Human Immunodeficiency Virus; MDD, major depressive disorder.

The subtype-stratified and overall-population norms yielded different estimates of structural abnormalities across brain disorders, with particularly pronounced differences in Subtypes 1 and 4 (**Figure 5** and **Extended data Figure 7)**. Details on regional metrics for subcortical volume, cortical volume, cortical thickness and surface area were provided in **Extended Data 1**. Overall-population norms tended to underestimate or overestimate individual structural deviations depending on the underlying subtype, as illustrated by sGMV in Alzheimer’s disease (**Figure 5a**). Moreover, extreme negative deviations (reflecting significant atrophy) were more evenly distributed across subtypes when using subtype-stratified norms, whereas overall-population norms tended to identify more extreme deviations in subtypes characterized by relatively low structural metrics, such as reduced cortical thickness in Subtype-3 (**Figure 5b**). Together with the simulation results, these findings suggest that subtype-stratified norms may provide a more individualized characterization of brain structural abnormalities across disorders.

Finally, we evaluated the longitudinal stability of subtype assignments in 252 individuals with follow-up MRI scans, including 63 HCs, 39 patients with MCI, 55 with AD, 77 with SVD, six with MS and 12 with AQP4Pos-NMOSD. The median follow-up interval was 12 months (IQR [7, 17]). Using baseline subtype assignments as the reference, the proportions retaining their original subtype assignments were 84.3%, 75.0%, 71.1% and 73.1% for Subtype 1-4, respectively (**Extended data Figure 7**).

### Subtype-stratified norms improve diagnostic, association and prognostic tasks compared to overall-population norms

Having demonstrated the potential advantages of subtype-stratified norms in quantifying brain structure deviations, we next investigated whether these improvements translated into better performance in differential diagnosis, clinical association and prognostic prediction, compared to the overall-population norms.

For differential diagnosis, we performed one-versus-rest and pairwise classifications across HCs and disease groups using XGBoost (**Figure 5c** and **Extended Data 1**). Structural deviations derived from either overall-population or subtype-stratified norms were used as predictors, together with age and sex. To address class imbalance, we down-sampled the majority class to match the minority class and divided the data into training and testing sets at a ratio of 7:3. Classification performance was evaluated using the area under the receiver operating characteristic curve (AUC), with differences between the two normative approaches (subtype-stratified versus overall-population norms) assessed using DeLong’s test. For clinical association, we examined the relationships between structural deviations and clinical measures using univariate partial Pearson’s correlations adjusted for age and sex, as well as multivariate elastic net regression. The regression models included age and sex as additional predictors and were evaluated using 5-fold cross-validation and out-of-fold R^2^ (**Figure 5d** and **Extended Data 1**). For prognostic prediction, we applied elastic net Cox regression with 5-fold cross-validation to predict physical disability worsening, relapse, and disease conversion in patients with multiple sclerosis (MS) and aquaporin-4 antibody-positive neuromyelitis optica spectrum disorder (AQP4Pos-NMOSD). Prognostic performance was evaluated using the out-of-fold concordance index (C-index), with additional risk-stratification analyses assessed using log-rank tests (**Figure 5e**). All analyses were conducted in the full sample and separately within each of the four structural subtypes. Performance differences between subtype-stratified and overall-population norms were quantified as ΔAUC, ΔR², and ΔC-index, respectively (**Extended Data 1)**. The positive delta indices were used to demonstrate whether there were advantages of subtype-stratified over overall-population norms.

For classification tasks, we mainly reported the one-versus-rest findings for simplicity and interpretability. The paired comparisons between groups can be found in **Extended Data 1**. For differential diagnosis, subtype-stratified norms yielded higher AUCs in 35 of 71 classification tasks (49%) and lower AUCs in the remaining 36 tasks (51%). Statistically significant improvements were observed in seven tasks (10%), with ΔAUCs ranging from 0.037 to 0.108 (DeLong’s test, p < 0.05). These included multiple system atrophy-parkinsonian type (MSA-P) (ΔAUC = 0.065, 95% CI [0.004, 0.140], p = 0.041) in all cases; idiopathic normal pressure hydrocephalus (iNPH) (ΔAUC = 0.037, 95% CI [0.008, 0.072], p = 0.011) in cases assigned to subtype-1, neuronal intranuclear inclusion disease (NIID) (ΔAUC = 0.064, 95% CI [0.005, 0.170], p = 0.014) in cases assigned to subtype-1, epilepsy (ΔAUC = 0.108, 95% CI [0.014, 0.249], p = 0.018) in cases assigned to subtype-1, major depressive disorder (MDD) (ΔAUC = 0.084, 95% CI [0.038, 0.133], p = 0.001) in subtype-1, cerebral small vessel disease (CSVD) (ΔAUC = 0.084, 95% CI [0.001, 0.173], p = 0.049) in subtype-2, and MS (ΔAUC = 0.059, 95% CI [0.022, 0.101], p = 0.001) in subtype-2. Performances were comparable between the two normative approaches in the remaining tasks (**Extended Data 1**).

For clinical association analyses, we mainly reported the multivariate elastic net regression findings. Details on the univariate correlation could be found in **Extended Data 1**. Subtype-stratified norms yielded higher out-of-fold R² values in 142 of 227 regression tasks (63%) and lower values in 85 tasks (37%) compared to the overall-population norms. Among these, the subtype-specific norms have improved R^2^ in 13% (29/227) regression tasks, with improved ΔR^2^ of median, IQR, 0.12 [0.056, 0.22] (all p<0.05) across all cases. These improvements were particularly evident in associations involving cognitive measures in healthy controls and patients with Parkinson’s disease (PD), MS, AQP4Pos-NMOSD, and epilepsy (**Figure 5d** and **Extended Data 1**).

For prognostic prediction, subtype-stratified norms yielded higher C-indices in nine of 15 tasks (60%) and lower values in six tasks (40%). Among these, the subtype-specific norms have improved C-index in 7% (1/15) available prognostic tasks, with improved ΔC-index of 0.21 [95%CI, 0.045, 0.38] (p=0.011) in cases assigned to subtype-2. Additional details and log-rank findings are provided in **Extended data Figure 7** and **Extended Data 1**.

### Independent validation of normal brain subtypes and stratified norms utilizing UK Biobank datasets

To evaluate the generalizability of our findings beyond the Chinese population, we independently examined brain structural subtypes and subtype-stratified norms in the UK Biobank. We included HCs and patients with brain disorders and repeated the subtype identification, normative modeling, and clinical analyses (HCs in UK Biobank were defined as participants without any record of neurological or psychiatric disorders, based on ICD-10 codes (F00-F99, G00-G99, with/without specific exclusions; **Extended data Figure 1**). Analyses were restricted to White British participants to reduce potential population heterogeneity, and a separate pseudo-normal brain reconstruction model was developed for this cohort. We additionally conducted GWAS to investigate the genetic correlates of the identified structural subtypes.

We identified four normal brain subtypes in the UK Biobank with broadly similar brain structural and clinical characteristics to those observed in the primary Chinese cohort (**Figure 6**). Notably, HCs in Subtypes 1 and 2 exhibited lower education levels and fluid intelligence scores than those in Subtypes 3 and 4. The application of subtype-stratified norms across nine brain disorders also yielded patterns broadly consistent with those observed in the primary cohort.

**Figure 6.**
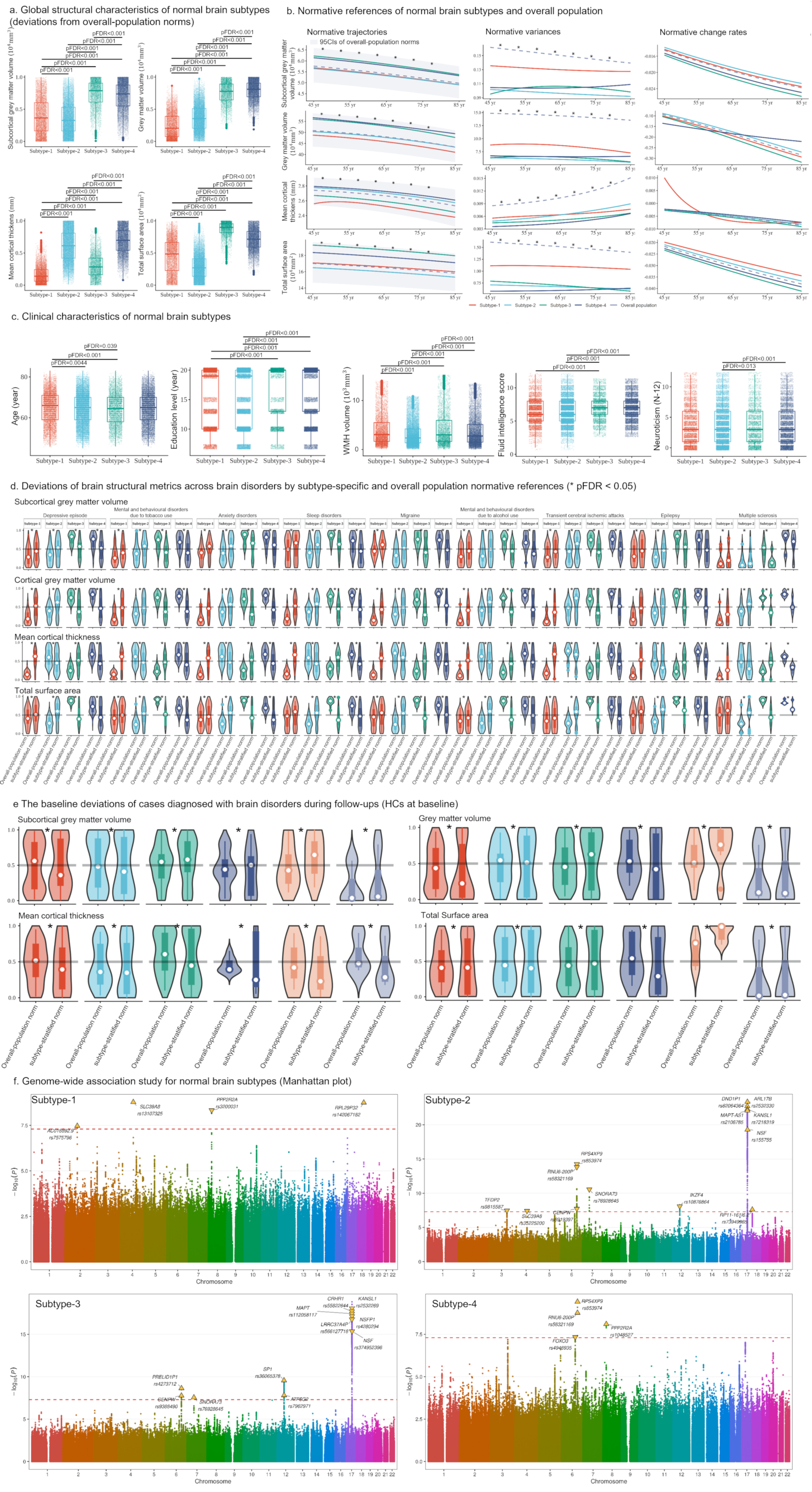
Independent validation of brain structure subtypes and stratified normative references in UK Biobank. **a**, Global structural characteristics of the normal brain subtypes in UK Biobank (n = 40,209, White British participants; deviations from the overall-population norms): subcortical grey matter volume, grey matter volume, mean cortical thickness and total surface area across Subtype-1-4, reproducing the subtype phenotypes identified in the Chinese cohort. **b**, Normative references of the subtypes and the overall population in UK Biobank: normative trajectories (left; shading, 95% CI of the overall population), normative variances (middle) and normative rates of growth (right) for the global metrics across the UK Biobank age range. Subtype-stratified norms again showed smaller variance than the overall-population norms. **c**, Clinical and demographic characteristics of the UK Biobank HC subtypes. Box plots as in Fig. 2; P values were FDR-corrected. **d**, Deviations of brain structural metrics across nine brain disorders in UK Biobank quantified by subtype-stratified versus overall-population norms, reproducing the patterns observed in the Chinese cohort; *pFDR < 0.05. **e,** the baseline deviations of HC at baseline and diagnosed with brain disorders during follow-ups, which could be early detected by subtype-stratified norms while hindered by overall-population norms; **f**, Genome-wide association study (GWAS) results for the four subtypes in UK Biobank (Manhattan plots; each subtype versus the other three subtypes; PLINK v2.0; dashed line, genome-wide significance threshold p = 5 × 10^-8^; annotation by FUMA). In total, 18 independent genome-wide significant loci were identified, of which five were shared across subtypes and all five showed antagonistic (opposite-direction) effects.

We further examined whether baseline structural deviations were associated with subsequent diagnoses of brain disorders. Among initially healthy participants who developed clinically diagnosed disorders during follow-up (median 32 months, IQR [15, 46]), including cerebrovascular disease, movement disorder, migraine, anxiety, depression episode, sleep disorder, and severe stress reaction and adjustment disorders, subtype-stratified norms revealed lower baseline centile scores that were less apparent using overall-population norms (**Extended data Figure 8**). In contrast, participants who remained free of diagnosed brain disorders exhibited median centile scores close to 0.5 across subtypes under subtype-stratified norms, whereas overall-population norms showed systematic differences across subtypes. We also evaluated the longitudinal stability of subtype assignments in 5,532 participants with follow-up MRI scans, including 5,207 HCs and 325 patients with brain disorders. Over a median follow-up interval of 28 months (IQR [26, 39]), 71.8%, 72.7%, 66.2%, and 80.6% of participants in Subtypes 1-4, respectively, retained their baseline subtype assignments.

GWAS across four brain subtypes by UK Biobank dataset revealed distinct and partially antagonistic genetic architectures underlying brain structural heterogeneity. In total, we identified 18 independent genome-wide significant loci, with only five regions shared across subtypes, all exhibiting antagonistic pleiotropy. Strong evidence for allelic heterogeneity emerged at SLC39A8, where rs13107325 (β = 0.224, p = 1.66 × 10⁻⁹) in Subtype-1 was associated with decreased cortical thickness and subcortical volumes, whereas rs35225200 (β = −0.164, p = 3.82 × 10⁻⁸) in Subtype-2 showed the opposite effect. This functional missense variant affects manganese and zinc transport, linking metal ion homeostasis to differential neurodevelopmental outcomes^28^. Similarly, PPP2R2A, which encodes a protein phosphatase 2A regulatory subunit critical for dendritic spine maintenance^29^, displayed opposite effects in Subtype-1 (β = −0.231, p = 4.63 × 10⁻⁹) and Subtype-4 (β = 0.177, p = 7.92 × 10⁻⁹), suggesting subtype-specific phosphorylation regulation of synaptic structure. The 17q21.31 locus encompassing CRHR1, which encodes the corticotropin-releasing hormone receptor central to HPA-axis-mediated neurodevelopment, showed fully reversed effects between Subtype-2 (β = 0.190, p = 4.57 × 10⁻²⁴) and Subtype-3 (β = −0.269, p = 8.50 × 10⁻¹⁹), likely reflecting the 17q21.31 inversion polymorphism associated with cortical expansion and synaptic density^30^. SNORA73 (rs76928645), involved in DNA damage repair via PARP1, and the 6q22.32 region spanning RPS4XP9/PRELID1P1 also exhibited opposing directions across subtypes, implicating differential demands on neuronal genomic integrity and Wnt-signalling-mediated surface area regulation^31,32^.

Beyond shared loci, each subtype harbored unique genes pointing to distinct biological pathways. Subtype-1 uniquely carried RPL29P32 and AC018892.9, suggesting non-coding regulatory mechanisms. Subtype-2 specifically implicated IKZF4 (neuroimmune transcription factor) and TFDP2 (cell-cycle regulator), indicating an interplay between glial immune signalling and developmental proliferation^33,34^. Subtype-3 exclusively featured SP1, a transcription factor essential for neuronal differentiation and synaptic plasticity^35^. Subtype-4 uniquely harbored FOXO3, a longevity-associated transcription factor that suppresses adult neurogenesis and modulates oxidative stress responses, connecting morphology to neuronal survival and ageing pathways^36^. These findings indicate that inter-subtype structural differences are systematically driven by dissociable gene-brain pathways spanning ion homeostasis, synaptic maintenance, neuroimmune signalling, transcriptional regulation, and neurogenesis.

### Development of brain health report agent by stratified norms for potential clinical application

To facilitate the clinical application of our subtype-stratified normative framework, we developed an automated Brain Health Report agent for individualized assessment of brain structural abnormalities (**Extended Data 2**). By using the Qoder agentic development platform (https://qoder.com/zh), the system generates bilingual (Chinese and English) reports summarizing global and regional structural deviations derived from both subtype-stratified and overall-population norms. We further integrated Qwen3.8-Max to provide medical and neuroscientific interpretations of these findings. The reports also include an abnormality risk score based on the number of structural metrics exhibiting extreme deviations, categorized as low (0), moderate (1-5), or high (>5). Finally, we developed a Brain Health Report agent, along with a web application, and released the agent on GitHub.

## Discussion

Interindividual heterogeneity in healthy brain structure poses a major challenge for accurate individualized neuroimaging assessment. Conventional population-averaged norms may not fully capture this heterogeneity, potentially limiting their sensitivity to subtle pathological alteration^12^. Here, using a large healthy cohort (n=29,571), with external validation in UK Biobank (n=40,209), we identified four brain structural subtypes based on individualized structural deviations from overall-population norms and established corresponding subtype-stratified norms. We further evaluated this framework in an independent UK Biobank cohort (n=40,209). Our findings demonstrated that subtype-stratified norms reduced normative variance and improved the quantification of simulated brain atrophy compared with overall-population norms. Applications across multiple neurological and psychiatric disorders revealed distinct patterns of individual structural deviations and improvements in clinical tasks, including diagnosis, association and prognostic tasks, and individualized brain health assessment. We also identified biological associations with the structural subtypes and developed an automated brain health reporting tool to facilitate the application of this framework. Together, these findings highlight the potential of phenotype-based stratification to improve individualized brain structural assessment.

Conventional brain norms regard healthy variation as one conditional distribution and folded intrinsic heterogeneity into the residual variance, which would widen centile bands and overlook subtle deviations. In this study, normal brain stratification is driven by the brain MRI phenotype. The four brain structural subtypes were largely independent of demographic, cognitive and conventional imaging phenotypic differences, which supports that the identified heterogeneity is an intrinsic structural attribute of healthy brains, rather than a derivative of demographic or behavioral phenotypes. The four subtypes describe coherent combinations of volume, thickness and surface area rather than a gradient of TIV^37,38^, of which Subtype-1 was characterized by low-level volume, low-level thickness and low-level area, Subtype-2 was characterized by medium-level volume, high-level thickness and low-level area, Subtype-3 was characterized by medium-level volume, low-level thickness and medium-level area, and Subtype-4 was characterized by high-level volume, medium-level thickness and high-level area. Notably, subtype-stratified trajectories showed lower normative variance than overall-population trajectories. These findings indicate that healthy brain structural heterogeneity is mainly manifested in dynamic developmental and ageing trajectories rather than static phenotypic differences, explaining the insufficient sensitivity of traditional population-averaged norms in capturing individual variations^39^. Critically, the four subtypes were reproduced in an independent prospective multicenter healthy cohort and UK Biobank dataset, implying the four brain structural subtypes reflect an intrinsic nature of the human brain independent of site and ethnicity. Moreover, associations with genetic variants suggest that the identified subtypes may reflect partially distinct biological factors, characterized by metal homeostasis (Subtype-1), neuroimmune and cell-cycle regulation (Subtype-2), transcriptional plasticity (Subtype-3), and apoptosis/neurogenesis (Subtype-4). Nevertheless, these findings do not necessarily establish discrete biological categories, as the identified subtypes may also represent different regions of continuous structural variation.

An important advantage of subtype-stratified norms is their potential to improve the quantification of individual brain structural abnormalities. Simulated atrophy brain experiments and applications across various brain disorders strongly validated the superiority of subtype-stratified norms in individualized quantification. Ovall-population norms tended to overestimate structural abnormalities in low-baseline subtypes (volume, thickness and area in Subtype 1; area in Subtype 2; thickness in Subtype 3) and underestimate deviations in high-baseline subtypes (thickness in Subtype 2; area in Subtype 3; volume and area in Subtype 4), which are precisely the false positives and false negatives that limit the clinical use of brain charts, while subtype-stratified norms accurately quantified subtle neurodegeneration as low as 1%, enabling reliable detection of mild and focal brain atrophy. The reconstructed pseudo-normal brain achieved high ICCs and subtype-assignment accuracies, especially for mild and focal atrophy (≤5% neurodegeneration and ≤88 involved metrics), the regime in which early detection matters most. Consistent quantitative differences across 19 neurological and psychiatric diseases further indicated that stratified norms reduce baseline heterogeneity, providing more precise individualized structural deviation quantification than population-averaged norms.

Beyond structural abnormality quantification, we evaluated whether subtype-stratified norms could improve clinically relevant applications. Notably, our results showed that subtype-stratified norms could improve differential classification in selected diagnostic classification, clinical association, and prognostic prediction tasks, although performance was comparable to overall-population norms in most analyses. These findings suggest that more individualized structural deviation estimates do not necessarily translate into consistently better clinical prediction. Diagnostic classification depends on multiple factors, including the separation between clinical groups, disease heterogeneity, and the predictive information contained in structural feature^40,41^. Clinical association with cognitive scores benefited from the subtype-stratified norms in some conditions, which implies that the accurate quantification could better reflect the clinical phenotypes than the overall-population norms. However, based on the available prognostic tasks on MS and AQP4Pos-NMOSD, only the prediction of future relapse benefited from the subtype-stratified norms, which needs further validation via diverse prognostic tasks across brain disorders. Overall, the principal contribution of subtype-stratified norms may lie in more individualized quantification of structural abnormalities, with potential downstream benefits for specific clinical applications^19,42^.

The independent UK Biobank analyses further supported the generalizability and potential clinical relevance of the proposed framework. In addition to reproducing broadly similar structural subtypes and normative patterns, we observed that initially healthy individuals who subsequently received diagnoses of brain disorders exhibited baseline structural deviations under subtype-stratified norms that were less apparent under overall-population norms. In contrast, individuals who remained free of diagnosed brain disorders generally showed more comparable centile distributions across subtypes when assessed using stratified norms. These findings raise the possibility that subtype-stratified normative modeling may help identify structural alterations preceding clinical diagnosis. However, the analyses were observational and included heterogeneous neurological and psychiatric outcomes. Further prospective studies are needed to determine whether these deviations provide incremental predictive value for disease onset beyond conventional normative models and established clinical risk factors.

The generalizability of the framework across independent cohorts also supports its potential for broader neuroimaging applications. To facilitate its implementation, we developed an automated Brain Health Report agent that integrates subtype-stratified and overall-population normative assessments into individualized reports of global and regional brain structural deviations. This tool provides an initial step toward making subtype-stratified normative modeling more accessible for research and potential clinical applications. Nevertheless, the accuracy of automated interpretations and reconstructed structural metrics, as well as the clinical utility of the reporting system, require further independent evaluation before routine clinical deployment.

Several limitations should be acknowledged. First, the 3D T1-weighted images in the primary dataset were preprocessed by FreeSurfer v7.3.2, which would impact the derived subtypes and needs further cross-validation with other FreeSurfer versions and other brain tissue segmentation algorithms. Second, pseudo-normal brain reconstruction assumes sufficient intact tissue to predict the rest, so accuracy degrades as neurodegeneration becomes severe and diffuse, and the confidence thresholds for reverting to the population reference require prospective calibration. In addition, although we demonstrated assignment consistency in a subset of cases with limited sample size and follow-up intervals, the assignment consistency of longitudinal images should be further validated in clinical practice to determine whether mixed assignments to similar subtypes affect final clinical decision-making. Third, the four subtypes are a coarse resolution, and larger samples may support finer partitions. Further, deviations were computed from structural metrics only, so function, perfusion and microstructure metrics are not yet integrated into the reference itself. Finally, the early-detection evidence is observational and derived from health-record or self-reported events, so prospective studies are needed to establish whether earlier deviation detection improves outcomes.

In summary, we identified healthy brain structure was organized into four biologically distinct and demographically independent phenotypes with dissociable genetic architectures. Norms built on them quantify individual deviation more accurately than population-averaged norms, resolve smaller and earlier changes across 25 brain disorders, providing a more precise and interpretable basis for individualized brain health assessment.

## Methods

### Participants and cohort design

The primary study cohort comprised 29,571 HCs collected from 112 centers across 34 provinces in China, with exclusion criteria including clinically-defined neurological disorders and psychiatric diseases. A total of 5,531 cases with brain disorders (19 brain disorders) were also included. All participants underwent MRI scanning (T1w and T2w-FLAIR imaging). Demographic information including age, sex, years of education, BMI and geographic distribution was systematically collected. Clinical scores included cognitive function (MMSE, Montreal Cognitive Assessment [MoCA]), emotional status (Hamilton Anxiety Scale [HAMA], Hamilton Depression Scale [HAMD]) and sleep quality (Pittsburgh Sleep Quality Index [PSQI]) for HCs and brain disorders. A set of cases with brain disorders also had other cognitive assessments including California Verbal Learning Test (CVLT), Brief Visuospatial Memory Test (BVMT), Symbol Digit Modalities Test (SDMT), Paced Auditory Serial Addition Test (PASAT), and physical assessments including Expanded Disability Status Scale (EDSS), Unified Parkinson’s Disease Rating Scale - Part III (UPDRS-III), and relapse. A set of cases had follow-ups on MR images and clinical assessments (follow-up MR scans of 252 cases [63 HCs, 39 MCI, 55 AD, 77 SVD, 6 MS and 12 AQP4Pos-NMOSD; follow-up duration = median, IQR 12 [7, 17] months]; follow-up clinical assessment of 364 cases [238 MS and 126 AQP4Pos-NMOSD on relapse and EDSS; follow-up duration = median 41 [IQR, 37, 61] months]). For independent validation, a prospective multicenter HC cohort (n=850) was collected. Cross-ethnic generalization validation was performed using UK Biobank cohort (n=40,209, here we only included White British participants to eliminate the potential effects of ethnicity) with matched imaging and clinical measures. A prospective multicenter healthy cohort was also acquired from 6 centers across China (**Extended data Figure 1**). Details on clinical information could be found in **Extended Data 1**. Quality control procedures for magnetic resonance images can be found in our previous work^4^.

### Brain structural metric calculation and individualized deviation calculation

A total of 229 quantitative brain structural metrics were extracted by the default “Recon-all” pipeline in FreeSurfer (Version 7.3.2), including nine global whole-brain metrics and 220 regional metrics. Regional metrics covered 16 subcortical volumetric features and 204 cortical features (cortical volume, thickness and surface area) defined by the Desikan-Killiany parcellation. Comparative analyses were additionally conducted using DU15NET, Brainnetome and Glasser atlases to validate the HC clustering of parcellation-based metric extraction. Based on our updated overall-population norms, individualized brain structural deviations were calculated for all cases, represented by centile scores (Z-score-based deviation quantification was adopted for comparative analysis).

### Normal brain subtype determination

Hierarchical clustering with Euclidean distance was employed to stratify HCs into distinct brain structural subtypes based on individualized brain structural deviation vectors (229 structural metrics for each vector). The cluster number was determined by the Elbow method, and clustering robustness was validated by comparative analyses with K-Means algorithm. Four brain structural subtypes were finally identified with distinct structural characteristics. Demographic, clinical, and conventional MRI measures among subtypes were analyzed and compared. All statistical comparisons were corrected for multiple testing using the FDR across related measures and subtypes.

### Stratified normative reference construction

GAMLSS was utilized to refit the normative references separately for the 229 brain structural metrics using HCs from each subtype, to establish four subtype-stratified norms, in addition to the overall-population norms. Lifespan developmental and ageing trajectories of global and regional brain metrics were analyzed for all five kinds of norms. Developmental peak ages, normative variance and change rates were quantitatively calculated for each subtype and the overall population. Trajectory differences in developmental patterns, peak ages and change rates across childhood, adulthood and the ageing population were compared among subtype-stratified and overall-population norms.

### Simulated neurodegeneration and pseudo-normal brain reconstruction

To test the quantitative superiority of subtype-stratified norms, simulated brain atrophy experiments were performed on 228 brain structural metrics (ventricular volume was excluded). Varying neurodegeneration percentages ranging from 0 to 10% were set for subtype-matched HC samples (n=1000 for each subtype). Two simulated brain sets were conducted. The first in “***Evaluation of subtype-stratified versus overall-population norms for brain atrophy quantification***” section involved all 228 structural metrics. The second in “***Application of subtype-stratified norms to brain disorders***” involved structural metrics ranging from 5 to 228 according to deviated metrics across the selected common disorders including mild cognitive impairment (MCI), AD, PD, CSVD and MS. An XGBoost algorithm was adopted to construct the individualized pseudo-normal brain reconstruction model^27^, with 70% features (the other 228 features excluding the targeted feature) as training and 30% as testing, and 1000 repeated resampling models to generate stable estimated value distributions for each metric. Here, 25,571 HCs were used for model training and the above-sampled 4,000 neurodegeneration simulation candidates were used for testing. Model performance was evaluated by ICC, as well as subtype assignment accuracy, precision and recall, with an optimal expected estimated value extraction strategy (quantiles across 2.5, 5, 25, 75, 95 and 97.5 percentiles, and mean values) and applicable thresholds (neurodegeneration ratio and involved metric number) determined via gradient simulation tests. Two-sided p values were FDR-corrected and an FDR p<0.05 was considered significant.

### Clinical application and multi-task evaluation

For clinical translational application, a brain disorder cohort covering neurodegenerative, cerebrovascular, autoimmune and psychiatric disorders, and other neurological diseases (total 19 clinically defined brain disorders in primary cohort, for details, see **Extended data Figure 1**) was included. Individual brain structural deviations quantified by subtype-stratified and overall-population norms were compared by paired Student’s t-test. Two-sided p values were FDR-corrected and a p<0.05 was considered significant.

We conducted differential diagnosis, clinical association and prognostic tasks to test whether the subtype-stratified norms performed better on conventional clinical tasks. Differential diagnosis tasks: To evaluate whether subtype-stratified norms derived deviations improve diagnostic discrimination, we trained XGBoost classifiers under one-vs-rest and pairwise (one-vs-one) strategies for each of the four brain subtypes and the overall population. One-vs-rest: each of the 20 diagnostic groups served as the positive class against all others; for non-HC targets, HC participants were subsampled to 10% of the remainder to prevent HC from dominating the “rest” class. Classes were then down-sampled to equal size (minority class size) and split 70/30 by stratified random sampling. Pairwise diagnosis: all 190 one-vs-one pairs among the 20 groups. For each task, a binary XGBoost classifier was trained, with the threshold set by Youden’s J (sensitivity + specificity - 1) on the test ROC curve. Test-set AUC (95% CI via DeLong), sensitivity, specificity, and accuracy were computed at the Youden-optimal threshold. Tasks with either class <20 participants were excluded.

Clinical association tasks: Associations between structural deviations and 12 clinical measures (MMSE, MoCA, CVLT, BVMT, SDMT, PASAT, relapse number, EDSS, UPDRS-III, HAMA, HAMD, PSQI) were examined using univariate and multivariate analyses in the overall population and within each subtype. Univariate analyses: partial Pearson’s correlations controlling for age and sex, with 95% CIs from 1,000 bootstraps (excluded if complete case n < 20). Multivariate analyses: Elastic net regression with all structural deviations as well as age and sex; α optimized by grid search (0-1, step 0.25) minimizing cross-validated mean squared error; performance evaluated by 1000 repeats of 5-fold cross-validation, reporting mean out-of-fold R^2^, adjusted R^2^, and 95% CIs. Identical analyses were applied across subtypes.

Prognostic tasks: Prognostic value was assessed in MS and AQP4Pos-NMOSD cohorts with longitudinal clinical information. Three outcomes were modeled: relapse during follow-up, EDSS progression, and conversion to secondary progressive MS (SPMS), with follow-up duration (months) as event time. For overall-population and subtype-specific deviations, elastic net-penalized Cox models were fitted per condition under pooled and subtype-stratified strategies (complete-case analysis; models fitted only with ≥20 subjects and ≥5 events). The primary measure was Harrell’s C-index (mean with 95% CIs across 1000 repeats). Participants were dichotomized at the median ensemble out-of-fold risk for Kaplan-Meier curves compared by log-rank test.

### Independent validation by UK Biobank

To validate the above findings in the primary cohort (Chinese population), we included independent cohorts (UK Biobank) involving HCs and patients with brain disorders (for details, see **Extended data Figure 1**) to conduct the HC clustering, stratified normative modeling, and clinical analyses as above. A pseudo-normal brain reconstruction model was separately developed for this population.

Additional GWAS for the brain structural subtypes in UK Biobank to reveal the potential genetic correlates was also conducted. Genetic analyses used UK Biobank genotyped and imputed data, restricted to autosomes 1-22 (GRCh37/hg19) and genetically defined White British participants. Exclusions included heterozygosity/missingness outliers, sex-chromosome aneuploidy, and discordant self-reported/genetic sex; ten genetic PCs were required. Imputed variants retained biallelic A/C/G/T SNPs with INFO≥0.80, minor allele frequency (MAF) ≥0.01, Hardy-Weinberg equilibrium p≥1×10^-6^, removing duplicates. Four subtype-specific binary GWAS were performed using a one-vs-rest design, in which participants assigned to the target subtype were coded as cases and those assigned to the remaining three subtypes were coded as controls. The same 37,228 participants contributed to each analysis, comprising 7,223 cases and 30,005 controls for Subtype 1; 15,747 cases and 21,481 controls for Subtype 2; 4,498 cases and 32,730 controls for Subtype 3; and 9,760 cases and 27,468 controls for Subtype 4. PLINK 2.0 additive models used imputed allele dosage, logistic regression with Firth fallback, adjusted for sex, mean-centered age, squared mean-centered age, and PC1-PC10. Genome-wide significance was p<5×10^-8^. Regression coefficients (β) represented log-odds per effect allele; ln(OR) when applicable. Manhattan and quantile-quantile plots were generated. LD clumping used an ancestry-matched reference: index SNPs p1=5×10^-8^; neighborhood p2<1×10^-5^; r²=0.1; 200-kb window. Lead SNPs were annotated with FUMA SNP2GENE per subtype using GRCh37/hg19 and 1000 Genomes Phase 3 European reference. Lead maximum p=5×10^-8^; candidate maximum p=0.05; minor allele frequency ≥0.01; independent significant SNPs r²<0.6; lead SNPs r²<0.1; LD blocks ≤250 kb merged; positional mapping within 10 kb of protein-coding genes. Functional annotations included consequence, Combined Annotation Dependent Depletion, RegulomeDB, chromatin state, and nearest gene. Univariate LD Score regression (LDSC) used standardized, harmonized summary statistics restricted to HapMap3 SNPs with 1000 Genomes European LD scores. SNP-based heritability (h²SNP) was estimated on the observed scale; LDSC intercept, mean *χ^2^*, and λGC were recorded. Bivariate LDSC estimated six pairwise genetic correlations; because one-vs-rest GWAS overlapped, the cross-trait intercept was estimated, not constrained. Two-sided p values were FDR-corrected and FDR p<0.05 was considered significant.

### Brain health report agent development

Leveraging the developed stratified norms and their derived deviations, we developed the individualized brain health report by Qoder (an agentic platform, https://qoder.com/zh). We also provided interpretations of the brain health report from medicine and neuroscience views by Qwen3.8-Max. In these reports, we provided both the whole and regional brain structural findings (both Chinese and English versions) based on subtype-stratified and overall-population norms. Finally, we developed an agent (named Brain Health Report agent) and released the agent on GitHub.

### Statistical Analysis

All statistical analyses were performed using R (version 4.4.2, R Foundation for Statistical Computing). Categorical data are presented as percentages and were compared with Pearson’s *χ^2^* test. Continuous and ranked data are displayed as the median and IQR and were compared by one-way analysis of variance or Kruskal-Wallis test. The statistical analyses for other analyses were described in the above sections. Note that for clinical tasks, the uncorrected p value was adopted for the exploratory analyses.

All p values were two-sided, and significance was set at P < 0.05. The data were analyzed from 29 December 2022 to 10 September 2026.

## Data Availability

Brain morphological imaging phenotype measures (approved by local centers) derived by FreeSurfer have been shared at GitHub (https://github.com/zhuozhizheng/Charting-Chinese-brain-health-and-neurological-disorders-across-lifespan). All the normative models, pseudo-normal brain construction models, and example data are updated and publicly available at Science Data Bank in China (https://doi.org/10.57760/sciencedb.o00133.00065).

## Acknowledgement

We acknowledge the collaborators who contributed data to Chinese Brain Health Imaging Consortium (CHART) and all the participants who take part in this national multicenter project.

This work was supported by a grant from the National Natural Science Foundation of China (NO. 82572171) (ZZ), National Key R&D Program of China (2025YFC3609700) (YL), the Chinese Institutes for Medical Research, Beijing (NO.CX23YZ01) (YL), the STI 2030-the major projects of the Brain Science and Brain-Inspired Intelligence Technology (2021ZD0200500) (XNZ), the Key Program of the National Natural Science Foundation of China (NO. 82330057) (YL), the Beijing Outstanding Young Scientist Program (JWZQ20240101025) (YL), Beijing Municipal Natural Science Foundation for Distinguished Young Scholars (No. JQ20035) (YL), the Major Fund for International Collaboration of National Natural Science Foundation of China (81220108014) (XNZ) and the National Basic Science Data Center ‘Interdisciplinary Brain Database for In vivo Population Imaging’ (ID-BRAIN) (XNZ). National Natural Science Foundation of China (82502453) (NW), R&D Program of Beijing Municipal Education Commission (KM202410025017) (NW).

## Author contributions

Study design: Zhizheng Zhuo, Ning Wu, Yaou Liu

Data analysis: Zhizheng Zhuo, Ning Wu, Renlong Zhang

Statistical analysis: Zhizheng Zhuo, Ning Wu

Data collection: Zhizheng Zhuo, Jiajia Zhu, Peiyu Huang, Li Chai, Peng Gao, Mingze Xu, Bingjie Lin, Jiajia Wang, Tiantian Hua, Lifang Liao, Xiaoyi Wu, Lu Bai, Rui Zhang, Ning Mao, Zaixu Cui, Xi-Nian Zuo, Ning Wu and Chinese Brain Health Imaging Consortium (CHART)

Manuscript writing: Zhizheng Zhuo

Manuscript editing: Jiajia Zhu, Peiyu Huang, Li Chai, Peng Gao, Mariam Zabihi, James Cole, Zaixu Cui, Xi-Nian Zuo,‪ Ning Wu and Yaou Liu

## Code availability

The main codes have been updated and publicly available at GitHub (https://github.com/zhuozhizheng/Charting-Chinese-brain-health-and-neurological-disorders-across-lifespan).

