## Extended data for "Brain Structural Phenotype-based Stratified Normative Modeling for Individualized Brain Assessment"

### *Extended data Methods, Results and Figures*

#### ***Extended data Methods***

##### ***Neuromaps association analysis***

We tried to reveal the potential molecular markers underlying the four brain structural subtypes. We associated the cortical metrics (overall-population normative reference derived deviations) with available molecular markers from the neuromaps (https://github.com/netneurolab/neuromaps) to identify the potential drivers of these heterogeneous brain phenotypes. We first associated 44 markers (see **Extended Data 1**) across the 68 cortical regions with the average cortical volume, cortical thickness and surface areas across the lifespan in four subtypes, respectively. Univariate spatial correlation analyses against a spin-based spatial null distribution (5000 permutations) were applied and an FDR-corrected p value across the markers and brain structural metrics was considered statistically significant. Additional multivariate linear regressions were conducted to determine to what extent (adjusted $R^2$) these markers could explain the variance of the cortical metrics in the four normal brain subtypes. Further, we tested whether these associated markers were robust across the lifespan in these subtypes by dividing HCs into age groups at 5-year intervals. Similar univariate spatial correlation analyses were conducted in each normal brain subtype across these age intervals. An FDR-corrected p value across the markers, brain structural metrics and age intervals was considered statistically significant.

#### ***Extended data Result***

##### ***Construction of subtype-stratified brain structural norms***

For GMV, earlier peak ages in Subtype-3 (peak age: 6.04, bootstrap 95% confidence intervals [CI] [5.51, 6.50] years), and later peak ages in Subtype-1 (6.72 [5.86, 7.43] years), Subtype-2 (6.94 [6.18, 7.54] years), Subtype-4 (6.82 [6.35, 7.22] years) were observed compared to the overall-population (6.59 [6.16, 7.03] years; all pFDR $< 0.001$) across the lifespan trajectories. For sGMV, later peak ages in Subtype-1 (19.31 [18.42, 20.11] years), Subtype-2 (20.44 [19.61, 21.23] years), Subtype-3 (20.49 [19.85, 21.05] years) and Subtype-4 (20.92 [19.93, 21.79] years) were observed compared to the overall-population (19.20, [18.45, 19.81] years; all pFDR $< 0.001$). For WMV, earlier peak ages in Subtype-1 (34.45 [33.86, 35.01] years), and later peak ages in Subtype-2 (36.81 [36.38, 37.21] years), Subtype-3 (36.42 [35.96, 36.91] years), Subtype-4 (37.00 [36.42, 37.62] years) were observed compared to the overall-population (36.24, [36.00, 36.50] years; all pFDR $< 0.001$). For total surface area, Subtype-4 showed a monotonically decreasing total surface area trajectory across 4-85 years, so no peak age could be estimated. Later peak ages in Subtype-1 (16.33 [15.02, 17.55] years), Subtype-2 (11.67 [10.12, 12.95] years), Subtype-3 (13.30 [12.52, 14.10] years) were observed compared to the overall-population (11.62, [10.68, 12.46] years; all pFDR $< 0.001$). The peak ages of ventricular volume and cortical thickness were unavailable as they showed consistently increasing and decreasing lifespan trajectories, respectively. Peak ages on the regional structural metrics including subcortical volume, cortical volume, cortical thickness and surface area were provided in **Extended data Figure 4**.

The change rates were obviously dispersed in children and older adults, as some subtypes showed higher or lower growth rates than the overall-population in some metrics. However, they were consistent in adults. These findings indicated that these subtypes have various growth rates at the period of rapid development in children and ageing in older adults, while remaining consistent during the stable adult period.

##### ***Molecular markers associated with the brain structural subtypes and their lifespan trajectories***

As shown in **Extended data Figure 5,** univariate spatial correlation analyses revealed that the spatial deviation patterns of normal brain subtypes were mainly associated with molecular factors including various serotonin (5-HT) receptors (5-HT2a, 5-HT4, 5-HT6) and transporter (5-HTT), dopamine receptors (D1 and D2) and transporter (DAT), γ-aminobutyric acid (GABA) receptor, acetylcholine receptor, glutamate receptor, norepinephrine transporter, synaptic vesicle glycoprotein 2A and translocator protein (TSPO). For cortical volume deviation patterns, the Subtype-1 (5/6) and Subtype-2 (5/5) mainly showed negative correlations (R ranges from -0.52 to -0.33; all $p_{spin}<0.05$), while Subtype-3 (8/8) and Subtype-4 (4/5) showed positive correlations (R ranges from 0.33 to 0.55; $p_{spin} <0.05$). In addition, 5-HTT showed a positive correlation in Subtype-1 (R=0.38; $p_{spin} <0.05$) and negative correlation in Subtype-4 (R=-0.4; $p_{spin} <0.05$). These associations are consistent with surface area showing mainly negative correlations (R=-0.51 to -0.32; $p_{spin} <0.05$) in Subtype-1 (7/8) and Subtype-2 (8/10), and positive correlation (R=0.32 to 0.59) in Subtype-3 (9/10) and Subtype-4 (3/4), indicating that cortical volume and surface area may be driven by shared molecular factors. However, for cortical thickness deviation patterns, the associations were complicated. Subtype-1 (5/9) and Subtype-3 (5/8) showed negative correlations (R=-0.6 to -0.28; $p_{spin}$ <0.05) with 5-HT6, D2, acetylcholine receptor, glutamate receptor, and norepinephrine transporter, while they showed positive correlations (4/9 and 3/8, respectively; R=0.38 to 0.69; $p_{spin}$ <0.05) with D1, 5-HTT, DAT and translocator protein. The Subtype-2 and Subtype-4 showed opposite correlation with the above receptors and transporters (3/11 and 4/4 for negative correlation, ranges from -0.70 to -0.38, $p_{spin}$ <0.05; 8/11 and 0/4 for positive correlation, ranges from 0.32 to 0.56, $p_{spin}$ <0.05). These findings implied that the cortical thickness and surface area are driven by distinct molecular factors. Multivariate regression analyses showed that these molecular markers can explain the variance of the cortical volume, cortical thickness and surface area in Subtype-1 well ($R^2$=0.44, 0.70, 0.38, respectively), Subtype-2 ($R^2$=0.56, 0.77, 0.47, respectively), Subtype-3 ($R^2$=0.63, 0.69, 0.45, respectively) and Subtype-4 ($R^2$=0.51, 0.66, 0.37, respectively). The higher variance explained for cortical thickness implied that the spatial patterns of cortical thickness are more sensitive to the molecular markers. Additional univariate analyses across the lifespan showed consistent spatial correlations with the molecular markers as above.

### ***Extended data Figures***

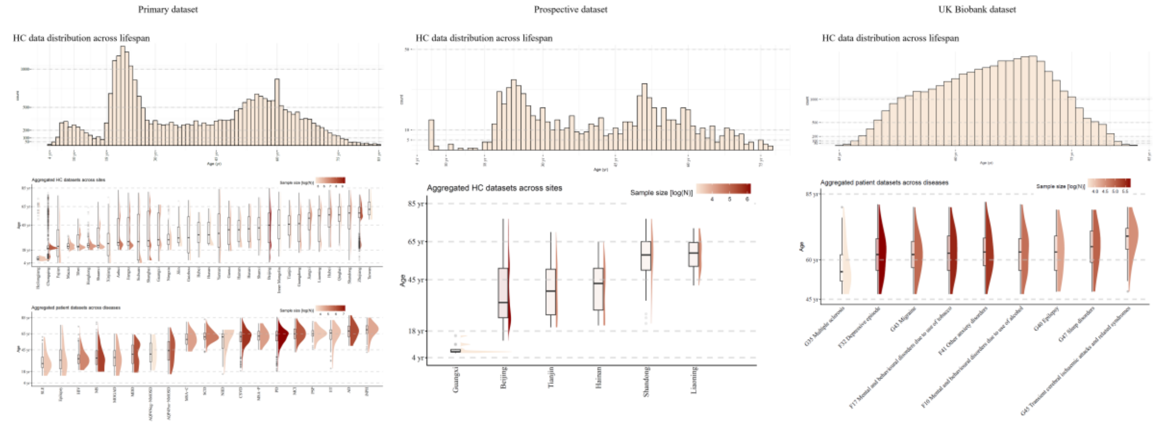


**Extended Data Figure 1 | Demographic composition of the primary, prospective and UK Biobank cohorts.**

a, Primary dataset (Chinese population, CHART consortium). Top, age distribution of 29,571 healthy controls (HCs) across the lifespan; middle, age distributions of the aggregated HC datasets across acquisition sites; bottom, age distributions of the aggregated patient datasets across the 19 brain disorders (5,531 patients). b, Prospective multicentre cohort of healthy volunteers ($n = 850$): age distribution across the lifespan (top) and across the six acquisition sites (Guangxi, Beijing, Tianjin, Hainan, Shandong and Liaoning; bottom). c, UK Biobank cohort (White British): age distribution of 40,209 healthy individuals across the lifespan (top) and age distributions of 1,426 patients across nine ICD-10-defined brain disorder categories (bottom). In the site- and disease-level panels, half-violin plots show age densities, embedded boxes show medians and interquartile ranges with whiskers, and colour intensity encodes sample size (log[N]).

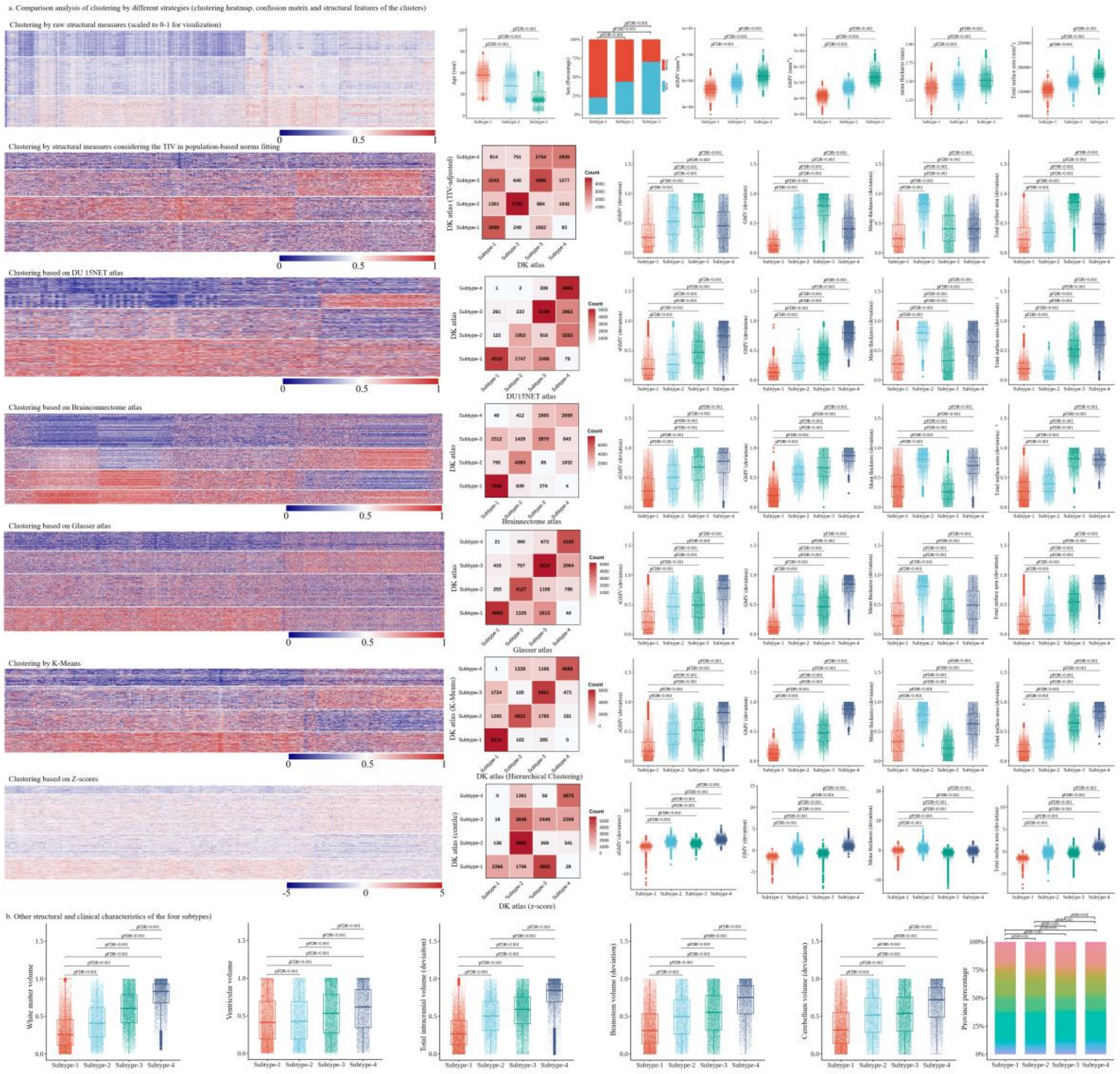


**Extended Data Figure 2 | Robustness of healthy-control clustering across parcellations, clustering strategies and deviation metrics, and baseline characteristics of the subtypes.**

a, Comparison analysis of clustering by different strategies (clustering heatmap, confusion matrix and structural features of the clusters). Left, clustering heatmaps (rows, HCs; columns, structural metrics) obtained when clustering was performed using structural metrics derived from raw values, TIV-considered population-based norm fitting, the DU15NET atlas, the Brainnetome atlas, the Glasser atlas, the K-Means algorithm, or Z-score-based deviations; middle, confusion matrices cross-tabulating each alternative solution against the primary Desikan-Killiany (DK) atlas hierarchical-clustering solution; right, distributions of global-metric deviations (subcortical grey matter volume, grey matter volume, mean cortical thickness and total surface area) across the four clusters of each solution, with FDR-corrected pairwise comparisons. b, Other structural and clinical characteristics of the four subtypes: total intracranial volume, brainstem volume and cerebellum volume (centiles), height, weight and provincial composition, with FDR-corrected pairwise p values.

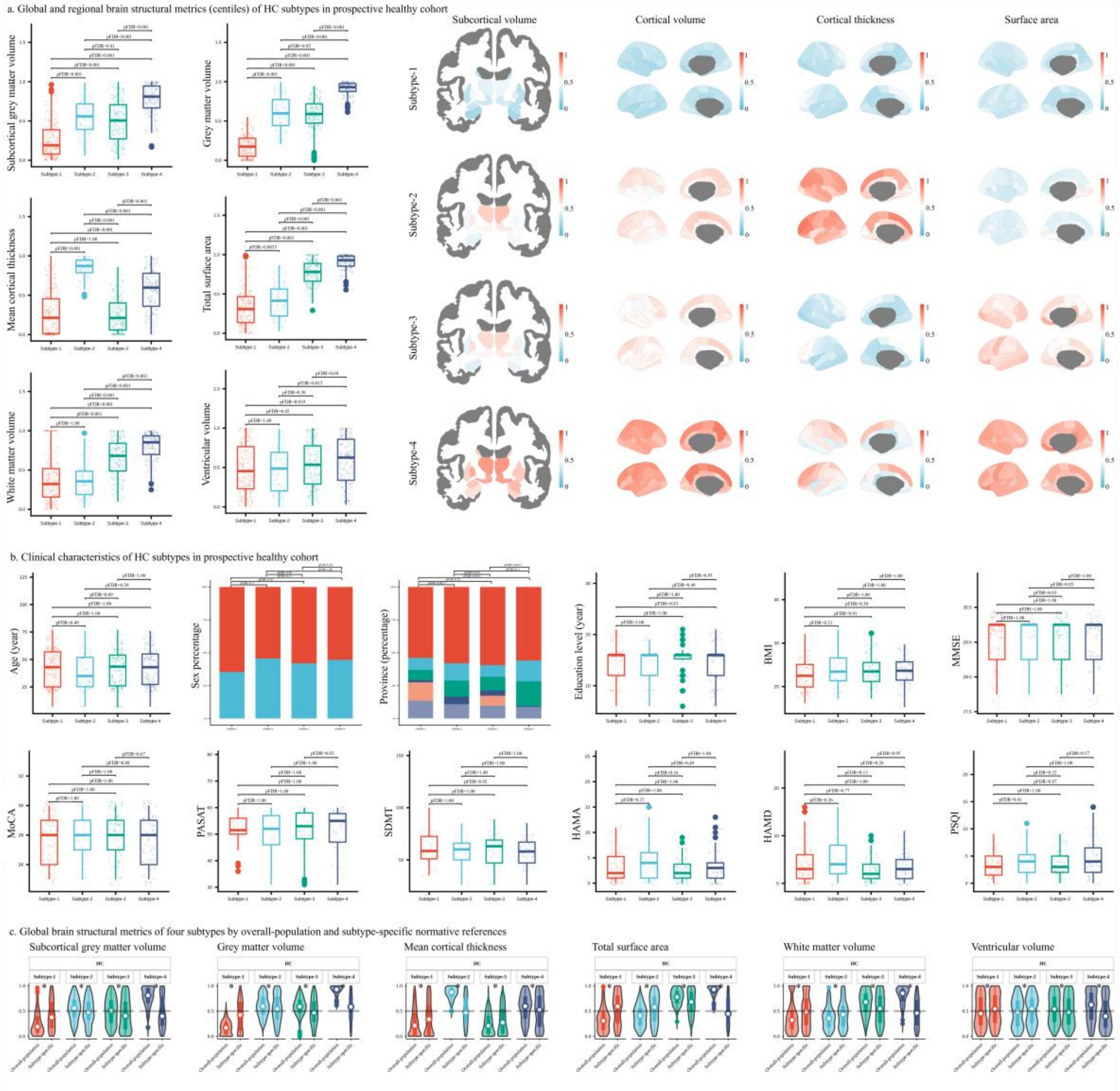


**Extended Data Figure 3 | Validation of normal brain subtypes in the prospective healthy cohort.**

a, Global and regional brain structural metrics (centiles) of HC subtypes in the prospective healthy cohort (n = 850). Left, global metrics (subcortical grey matter volume, grey matter volume, mean cortical thickness, total surface area, white matter volume and ventricular volume) with FDR-corrected pairwise comparisons; right, regional centile maps of subcortical volume, cortical volume, cortical thickness and surface area for each subtype. b, Clinical characteristics of HC subtypes in the prospective cohort: age, sex percentage, province percentage, education level, BMI, MMSE, MoCA, PASAT, SDMT, HAMA, HAMD and PSQI, with FDR-corrected pairwise comparisons. c, Global brain structural metrics of the four subtypes quantified by the overall-population and by the subtype-specific normative references (paired violins per subtype); asterisks, statistically significant differences.

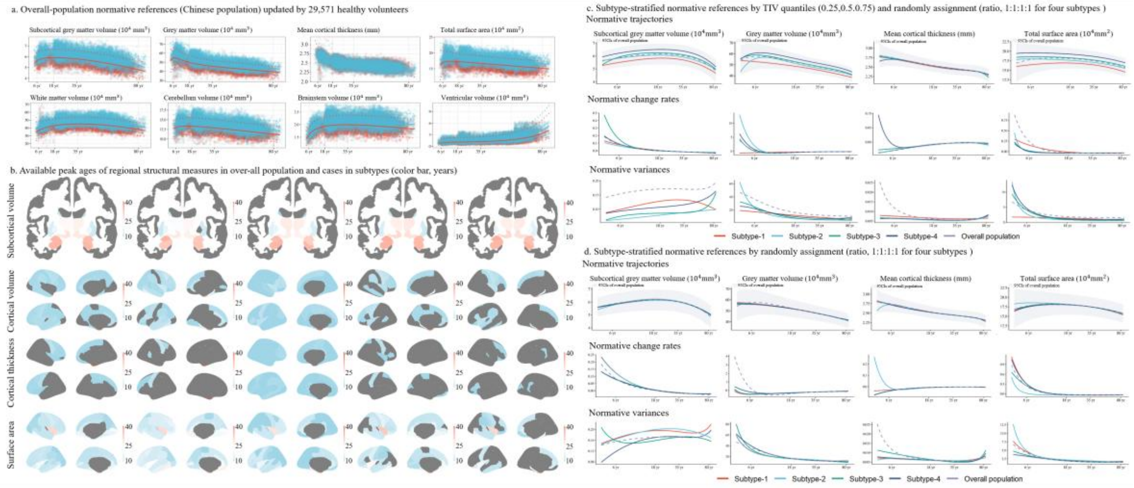


**Extended Data Figure 4 | Overall-population normative references and sensitivity analyses of subtype-stratified normative references.**

a, Overall-population normative references (Chinese population) updated with 29,571 HCs, shown for eight global structural metrics (subcortical grey matter volume, grey matter volume, mean cortical thickness, total surface area, white matter volume, cerebellum volume, brainstem volume and ventricular volume). Scatter points show individual observations (blue, HCs; red, patients with brain disorders); solid lines, GAMLSS-fitted mean trajectories; dashed lines, 95% intervals. b, Available peak ages (colour bar, years) of regional structural measures (subcortical volume, cortical volume, cortical thickness and surface area; rows) in the overall population and in the four subtypes (columns); grey, regions without an identifiable peak age. c, Sensitivity analysis in which subtypes were redefined by total intracranial volume (TIV) quantiles (0.25/0.50/0.75): subtype-stratified normative trajectories (top), change rates (middle), and variances and (bottom) for four global metrics, with the 95% CIs of the overall-population reference shown for comparison. d, Negative-control analysis in which HCs were randomly assigned to four pseudo-subtypes (1:1:1:1): normative trajectories (top), rates of growth (middle) and variances (bottom). Lines denote Subtype-1-4 and the overall population as in the figure legend.

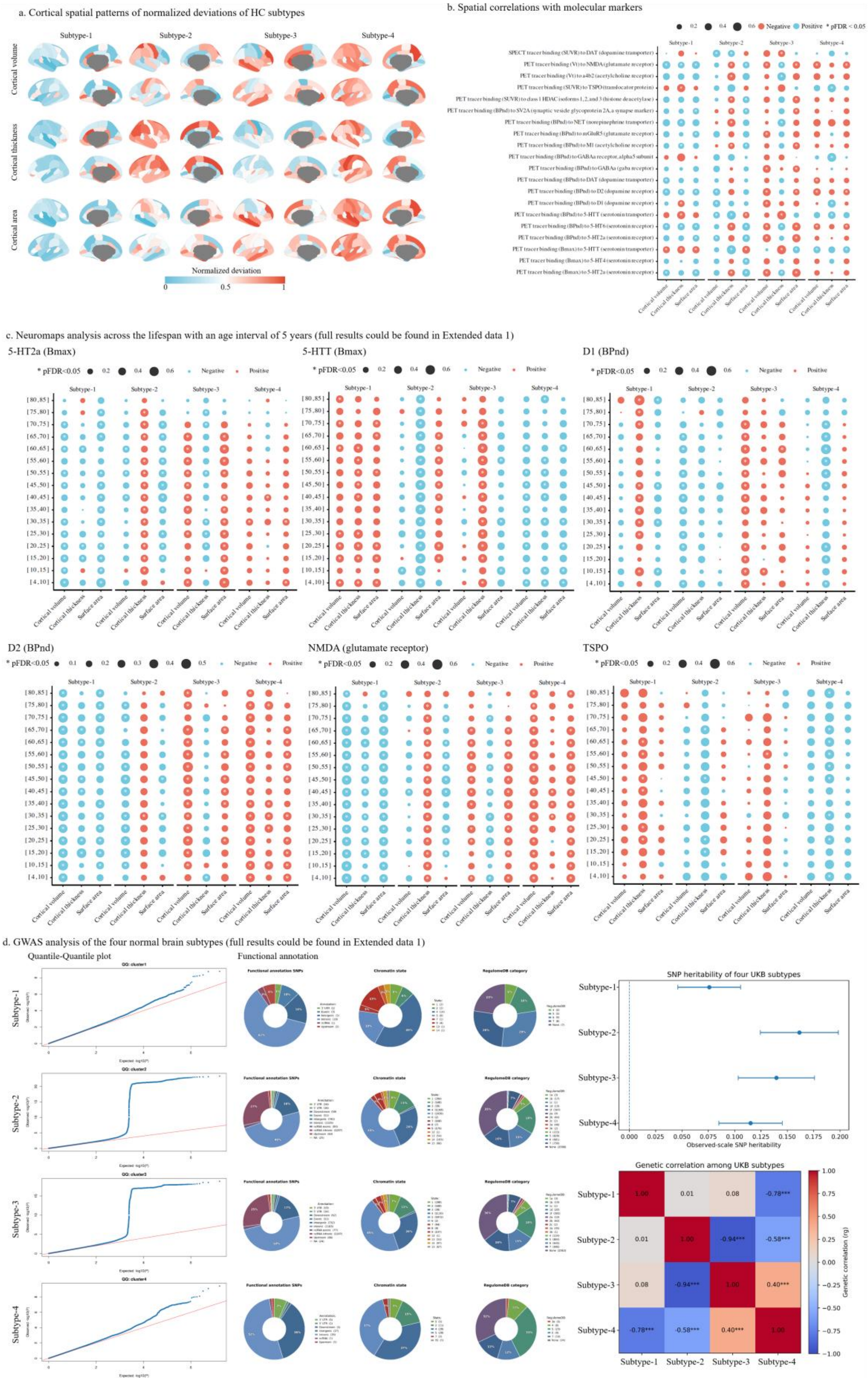

a. Cortical spatial patterns of normalized deviations of HC subtypes
Subtype-1 Subtype-2 Subtype-3 Subtype-4
Cortical volume
Cortical thickness
Cortical area
Normalized deviation
0 0.5 1

b. Spatial correlations with molecular markers
0.2 0.4 0.6 Negative Positive * pFDR < 0.05
Subtype-1 Subtype-2 Subtype-3 Subtype-4
SPECT tracer binding (SUVR) to DAT (dopamine transporter)
PET tracer binding (Vt) to NMDA (glutamate receptor)
PET tracer binding (Vt) to a4b2 (acetylcholine receptor)
PET tracer binding (SUVR) to TSPO (translocator protein)
PET tracer binding (SUVR) to class 1 HDAC isoforms 1, 2, and 3 (histone deacetylase)
PET tracer binding (BPnd) to SV2A (synaptic vesicle glycoprotein 2A, a synapse marker)
PET tracer binding (BPnd) to NET (norepinephrine transporter)
PET tracer binding (BPnd) to mGluR5 (glutamate receptor)
PET tracer binding (BPnd) to M1 (acetylcholine receptor)
PET tracer binding (BPnd) to GABAa receptor, alpha5 subunit
PET tracer binding (BPnd) to GABAa (gaba receptor)
PET tracer binding (BPnd) to DAT (dopamine transporter)
PET tracer binding (BPnd) to D2 (dopamine receptor)
PET tracer binding (BPnd) to D1 (dopamine receptor)
PET tracer binding (BPnd) to 5-HTT (serotonin transporter)
PET tracer binding (BPnd) to 5-HT6 (serotonin receptor)
PET tracer binding (BPnd) to 5-HT2a (serotonin receptor)
PET tracer binding (Bmax) to 5-HTT (serotonin transporter)
PET tracer binding (Bmax) to 5-HT4 (serotonin receptor)
PET tracer binding (Bmax) to 5-HT2a (serotonin receptor)
Cortical volume Cortical thickness Surface area Cortical volume Cortical thickness Surface area Cortical volume Cortical thickness Surface area Cortical volume Cortical thickness Surface area

c. Neuromaps analysis across the lifespan with an age interval of 5 years (full results could be found in Extended data 1)

5-HT2a (Bmax)
* pFDR<0.05 0.2 0.4 0.6 Negative Positive
Subtype-1 Subtype-2 Subtype-3 Subtype-4
[80,85] [75,80] [70,75] [65,70] [60,65] [55,60] [50,55] [45,50] [40,45] [35,40] [30,35] [25,30] [20,25] [15,20] [10,15] [4,10]
Cortical volume Cortical thickness Surface area Cortical volume Cortical thickness Surface area Cortical volume Cortical thickness Surface area Cortical volume Cortical thickness Surface area

5-HTT (Bmax)
* pFDR<0.05 0.2 0.4 0.6 Negative Positive
Subtype-1 Subtype-2 Subtype-3 Subtype-4
[80,85] [75,80] [70,75] [65,70] [60,65] [55,60] [50,55] [45,50] [40,45] [35,40] [30,35] [25,30] [20,25] [15,20] [10,15] [4,10]
Cortical volume Cortical thickness Surface area Cortical volume Cortical thickness Surface area Cortical volume Cortical thickness Surface area Cortical volume Cortical thickness Surface area

D1 (BPnd)
* pFDR<0.05 0.2 0.4 0.6 Negative Positive
Subtype-1 Subtype-2 Subtype-3 Subtype-4
[80,85] [75,80] [70,75] [65,70] [60,65] [55,60] [50,55] [45,50] [40,45] [35,40] [30,35] [25,30] [20,25] [15,20] [10,15] [4,10]
Cortical volume Cortical thickness Surface area Cortical volume Cortical thickness Surface area Cortical volume Cortical thickness Surface area Cortical volume Cortical thickness Surface area

D2 (BPnd)
* pFDR<0.05 0.1 0.2 0.3 0.4 0.5 Negative Positive
Subtype-1 Subtype-2 Subtype-3 Subtype-4
[80,85] [75,80] [70,75] [65,70] [60,65] [55,60] [50,55] [45,50] [40,45] [35,40] [30,35] [25,30] [20,25] [15,20] [10,15] [4,10]
Cortical volume Cortical thickness Surface area Cortical volume Cortical thickness Surface area Cortical volume Cortical thickness Surface area Cortical volume Cortical thickness Surface area

NMDA (glutamate receptor)
* pFDR<0.05 0.2 0.4 0.6 Negative Positive
Subtype-1 Subtype-2 Subtype-3 Subtype-4
[80,85] [75,80] [70,75] [65,70] [60,65] [55,60] [50,55] [45,50] [40,45] [35,40] [30,35] [25,30] [20,25] [15,20] [10,15] [4,10]
Cortical volume Cortical thickness Surface area Cortical volume Cortical thickness Surface area Cortical volume Cortical thickness Surface area Cortical volume Cortical thickness Surface area

TSPO
* pFDR<0.05 0.2 0.4 0.6 Negative Positive
Subtype-1 Subtype-2 Subtype-3 Subtype-4
[80,85] [75,80] [70,75] [65,70] [60,65] [55,60] [50,55] [45,50] [40,45] [35,40] [30,35] [25,30] [20,25] [15,20] [10,15] [4,10]
Cortical volume Cortical thickness Surface area Cortical volume Cortical thickness Surface area Cortical volume Cortical thickness Surface area Cortical volume Cortical thickness Surface area

d. GWAS analysis of the four normal brain subtypes (full results could be found in Extended data 1)
Quantile-Quantile plot
Functional annotation

Subtype-1
QQ: cluster1
Observed -log10(P)
0 2 4 6 8
Expected -log10(P)
0 2 4 6
Functional annotation SNPs
Chromatin state
RegulomeDB category

Subtype-2
QQ: cluster2
Observed -log10(P)
0 5 10 15 20
Expected -log10(P)
0 2 4 6
Functional annotation SNPs
Chromatin state
RegulomeDB category

Subtype-3
QQ: cluster3
Observed -log10(P)
0 5 10 15
Expected -log10(P)
0 2 4 6
Functional annotation SNPs
Chromatin state
RegulomeDB category

Subtype-4
QQ: cluster4
Observed -log10(P)
0 2 4 6 8
Expected -log10(P)
0 2 4 6
Functional annotation SNPs
Chromatin state
RegulomeDB category

SNP heritability of four UKB subtypes
Subtype-1
Subtype-2
Subtype-3
Subtype-4
0.000 0.025 0.050 0.075 0.100 0.125 0.150 0.175 0.200
Observed-scale SNP heritability

Genetic correlation among UKB subtypes
Subtype-1 1.00 0.01 0.08 -0.78***
Subtype-2 0.01 1.00 -0.94*** -0.58***
Subtype-3 0.08 -0.94*** 1.00 0.40***
Subtype-4 -0.78*** -0.58*** 0.40*** 1.00
Subtype-1 Subtype-2 Subtype-3 Subtype-4
1.00 0.75 0.50 0.25 0.00 −0.25 −0.50 −0.75 −1.00
Genetic correlation (rg)

**Extended Data Figure 5 | Lifespan molecular correlates of subtype cortical deviations and genetic architecture of the subtypes.**

a, Cortical spatial patterns of lifespan-averaged normalized deviations (cortical volume, cortical thickness and cortical surface area) for each subtype. Colour scale, normalized deviation. b, Spatial correlations of subtype deviation patterns with the statistically significant cortical molecular markers (neurotransmitter receptors, transporters and glial functional proteins obtained from neuromaps). Rows, molecular markers; columns, cortical metric x subtype combinations; dot colour, subtype and direction of association; dot size, correlation magnitude. Statistical significance was assessed against a spin-based spatial null distribution (5,000 permutations) with FDR correction across markers and metrics. c, Neuromaps analysis across the lifespan with an age interval of 5 years: spatial correlations (bubble size, absolute correlation; colour, sign; asterisks, $pFDR < 0.05$ by spin-based spatial null tests) between the cortical volume, cortical thickness and surface area deviation patterns of each subtype and six representative molecular markers (5-HT2a, 5-HTT, D1, D2, NMDA/glutamate receptor and TSPO); full results in Extended Data 1. d, GWAS analysis of the four normal brain subtypes: quantile-quantile plots, functional annotation of associated SNPs (annotation class, chromatin state and RegulomeDB category), SNP-based heritability of the four subtypes, and pairwise genetic correlations among subtypes; full results in Extended Data 1.

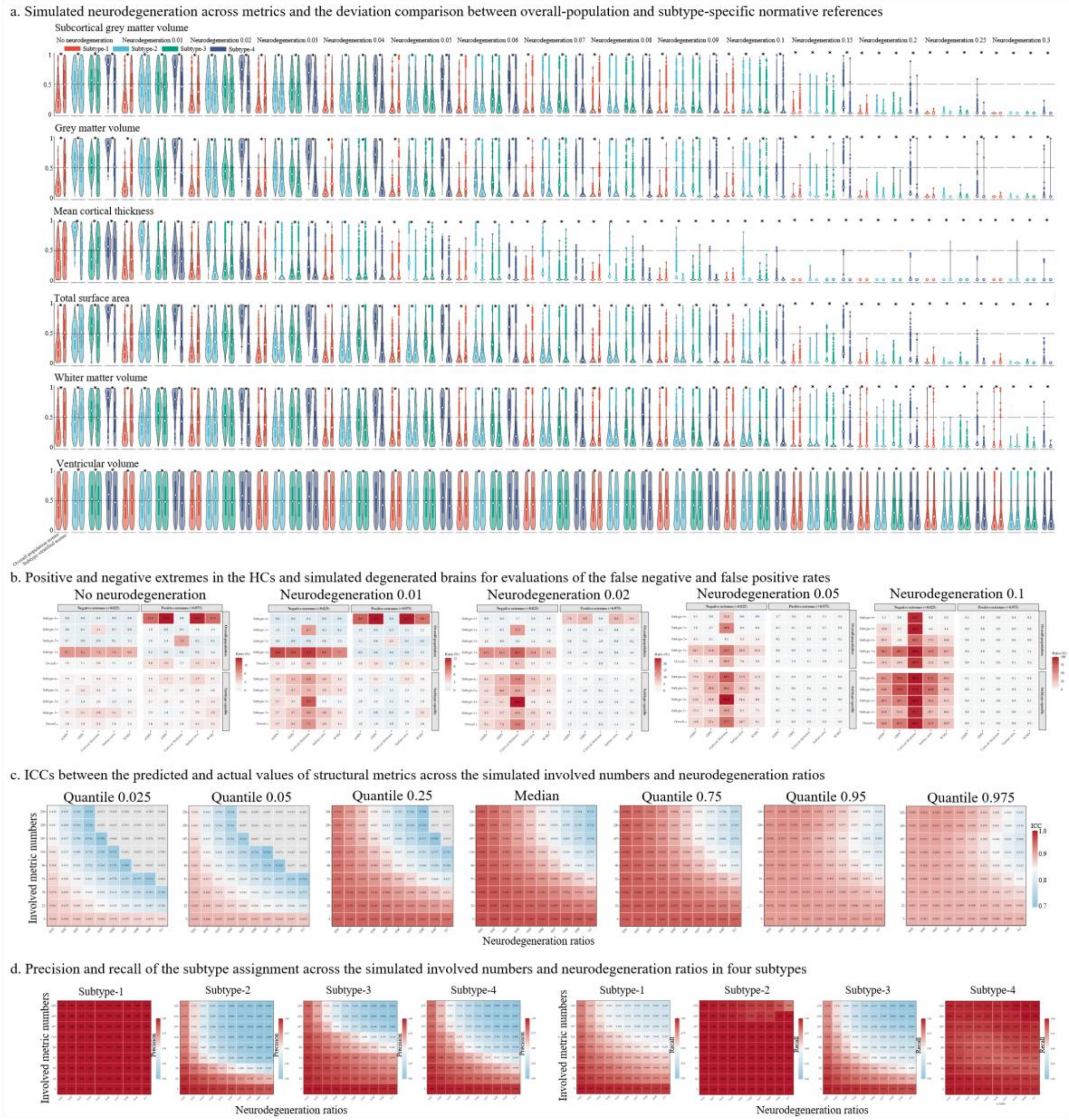


**Extended Data Figure 6 | Extended simulated brain degeneration experiments: deviation quantification, false-positive/false-negative rates, pseudo-normal prediction and subtype assignment.**

a, Simulated brain degeneration across metrics and deviation comparison between overall-population and subtype-specific normative references: violin distributions for six global metrics (rows: subcortical grey matter volume, grey matter volume, mean cortical thickness, total surface area, white matter volume and ventricular volume) at degeneration ratios from 0 (no degeneration) to 0.1 for the four subtypes under both references; asterisks, significant differences. b, Positive and negative extremes (centile $< 0.025$ and $> 0.975$) in HCs and simulated degenerated brains for evaluation of false-negative and false-positive rates, at degeneration ratios of 0, 0.01, 0.02, 0.05 and 0.1; heatmaps show percentages per subtype and metric for the overall-population and subtype-specific norms. c, ICCs between the predicted and actual values of structural metrics across simulated involved metric numbers and degeneration ratios, for each summary statistic (quantiles 0.025, 0.05, 0.25, 0.5, 0.75, 0.95 and 0.975). d, Precision and recall of subtype assignment across simulated involved metric numbers and degeneration ratios in the four subtypes.

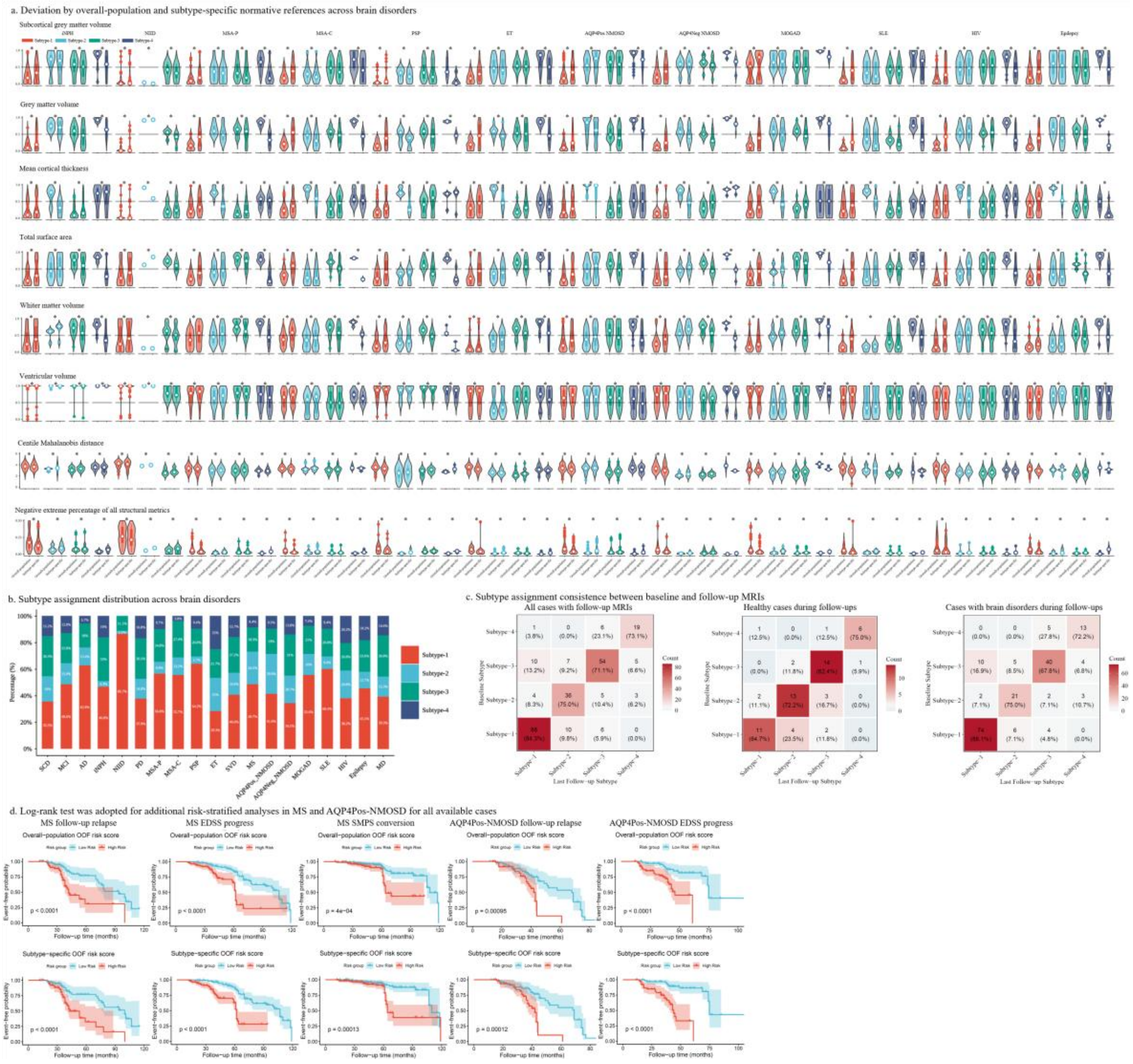


**Extended Data Figure 7 | Deviations across additional brain disorders, subtype assignment stability, and prognostic risk stratification.**

a, Deviations quantified by overall-population and subtype-specific normative references across brain disorders (columns) for global metrics, centile Mahalanobis distance and negative extreme percentage of all structural metrics (rows); paired violins per subtype show the two references; asterisks, significant differences. b, Subtype assignment distribution across brain disorders (stacked percentages). c, Subtype assignment consistency between baseline and follow-up MRIs: confusion matrices (baseline subtype versus last follow-up subtype) for all cases with follow-up MRIs, for healthy cases during follow-up, and for cases with brain disorders during follow-up. d, Log-rank risk-stratified analyses in MS and AQP4Pos-NMOSD for all available cases: Kaplan-Meier event-free survival curves of low- and high-risk groups dichotomized at the median out-of-fold (OOF) risk score derived from overall-population (top) and subtype-specific (bottom) norms, for MS follow-up relapse, MS EDSS progression, MS conversion to secondary progressive MS, AQP4Pos-NMOSD follow-up relapse and AQP4Pos-NMOSD EDSS progression; p values, log-rank tests.

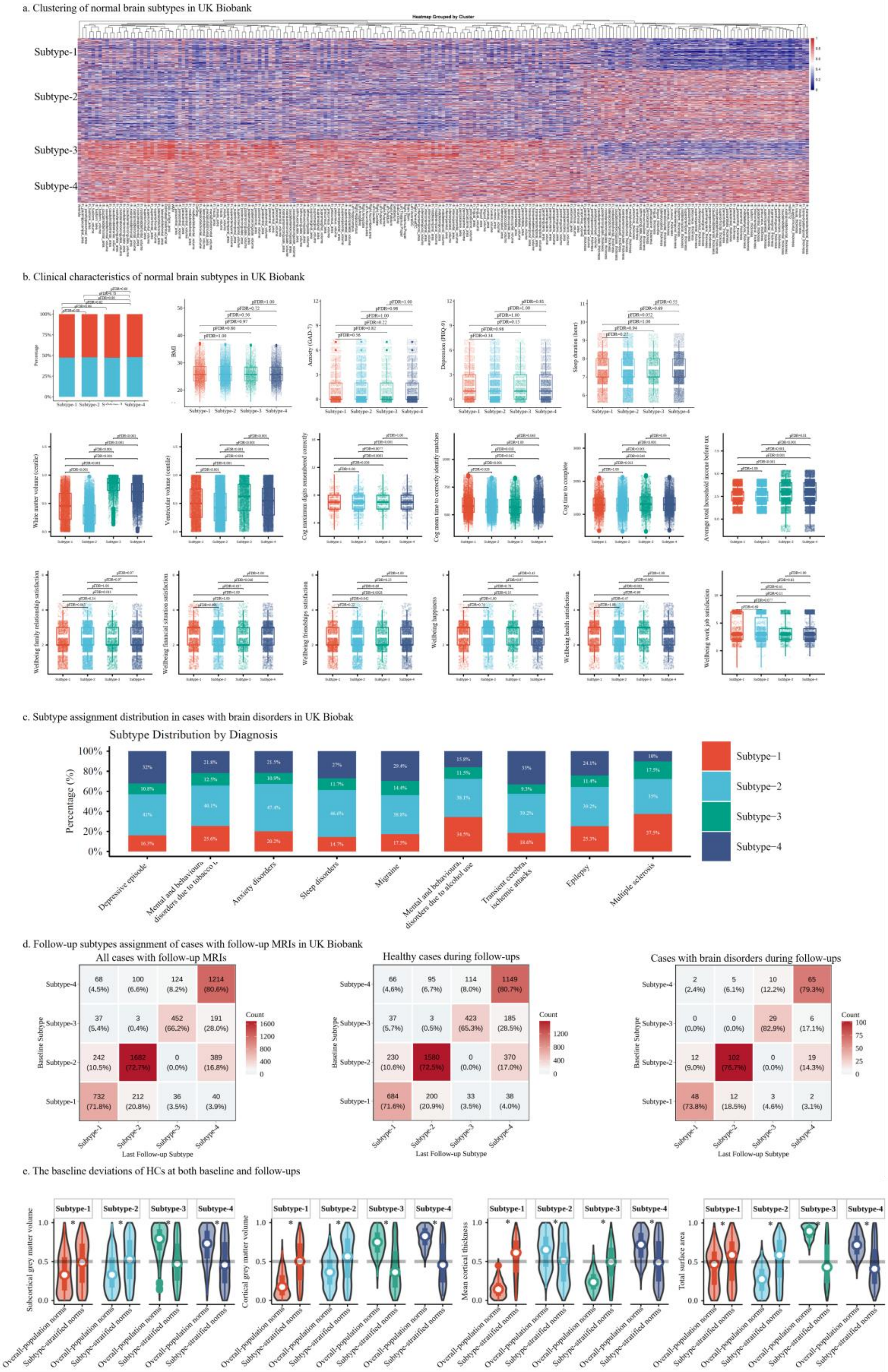

a. Clustering of normal brain subtypes in UK Biobank
Heatmap Grouped by Cluster
Subtype-1
Subtype-2
Subtype-3
Subtype-4
1 0.8 0.6 0.4 0.2 0
b. Clinical characteristics of normal brain subtypes in UK Biobank
Percentage
100% 75% 50% 25% 0%
Subtype-1 Subtype-2 Subtype-4
BMI
50 40 30 20
pFDR=1.00
pFDR=0.72
pFDR=0.56
pFDR=0.97
pFDR=0.80
pFDR=1.00
Subtype-1 Subtype-2 Subtype-3 Subtype-4
Anxiety (GAD-7)
12 9 6 3 0
pFDR=1.00
pFDR=0.98
pFDR=1.00
pFDR=0.22
pFDR=0.82
pFDR=0.56
Subtype-1 Subtype-2 Subtype-3 Subtype-4
Depression (PHQ-9)
12 9 6 3 0
pFDR=0.81
pFDR=1.00
pFDR=1.00
pFDR=0.15
pFDR=0.98
pFDR=0.34
Subtype-1 Subtype-2 Subtype-3 Subtype-4
Sleep duration (hour)
11 10 9 8 7 6
pFDR=0.55
pFDR=0.69
pFDR=0.052
pFDR=1.00
pFDR=0.94
pFDR=0.27
Subtype-1 Subtype-2 Subtype-3 Subtype-4
White matter volume (centile)
1.5 1.0 0.5 0.0
pFDR<0.001
pFDR<0.001
pFDR<0.001
pFDR<0.001
pFDR<0.001
pFDR<0.001
Subtype-1 Subtype-2 Subtype-3 Subtype-4
Ventricular volume (centile)
1.5 1.0 0.5 0.0
pFDR<0.001
pFDR<0.001
pFDR<0.001
pFDR<0.001
pFDR<0.001
pFDR<0.001
Subtype-1 Subtype-2 Subtype-3 Subtype-4
Cog maximum digits remembered correctly
16 12 8 4
pFDR=1.00
pFDR<0.001
pFDR=0.0077
pFDR=0.0001
pFDR=0.036
pFDR=1.00
Subtype-1 Subtype-2 Subtype-3 Subtype-4
Cog mean time to correctly identify matches
1000 750 500
pFDR=1.00
pFDR=0.042
pFDR<0.001
Subtype-1 Subtype-2 Subtype-3 Subtype-4
Cog time to complete
3000 2000 1000
pFDR<0.001
pFDR<0.001
pFDR=0.013
pFDR=1.00
Subtype-1 Subtype-2 Subtype-3 Subtype-4
Average total household income before tax
7.5 5.0 2.5 0.0
pFDR<0.001
pFDR<0.001
pFDR<0.001
pFDR<0.001
pFDR=1.00
Subtype-1 Subtype-2 Subtype-3 Subtype-4
Wellbeing family relationship satisfaction
6 4 2
pFDR=0.97
pFDR=0.97
pFDR=1.00
pFDR=0.011
pFDR=0.54
Subtype-1 Subtype-2 Subtype-3 Subtype-4
Wellbeing financial situation satisfaction
6 4 2
pFDR=1.00
pFDR=0.037
pFDR=1.00
pFDR=1.00
Subtype-1 Subtype-2 Subtype-3 Subtype-4
Wellbeing friendships satisfaction
6 4 2
pFDR=1.00
pFDR=0.69
pFDR=0.042
pFDR=0.22
Subtype-1 Subtype-2 Subtype-3 Subtype-4
Wellbeing happiness
6 4 2
pFDR=1.00
pFDR=0.74
Subtype-1 Subtype-2 Subtype-3 Subtype-4
Wellbeing health satisfaction
6 4 2
pFDR=1.00
pFDR=0.47
Subtype-1 Subtype-2 Subtype-3 Subtype-4
Wellbeing work job satisfaction
10 5 0
pFDR=1.00
pFDR=0.11
pFDR=0.077
pFDR=0.69
Subtype-1 Subtype-2 Subtype-3 Subtype-4
c. Subtype assignment distribution in cases with brain disorders in UK Biobak
Subtype Distribution by Diagnosis
Percentage (%)
100% 80% 60% 40% 20% 0%
32% 10.8% 41% 16.3%
Depressive episode
21.8% 12.5% 40.1% 25.6%
Mental and behavioura disorders due to tobacco
21.5% 10.9% 47.4% 20.2%
Anxiety disorders
27% 11.7% 46.6% 14.7%
Sleep disorders
29.4% 14.4% 38.8% 17.5%
Migraine
15.8% 11.5% 38.1% 34.5%
Mental and behavioural disorders due to alcohol use
33% 9.3% 39.2% 18.6%
Transient cerebral ischemic attacks
24.1% 11.4% 39.2% 25.3%
Epilepsy
10% 17.5% 35% 37.5%
Multiple sclerosis
Subtype−1
Subtype−2
Subtype−3
Subtype−4
d. Follow-up subtypes assignment of cases with follow-up MRIs in UK Biobank
All cases with follow-up MRIs
Baseline Subtype
Subtype-4: 68 (4.5%) 100 (6.6%) 124 (8.2%) 1214 (80.6%)
Subtype-3: 37 (5.4%) 3 (0.4%) 452 (66.2%) 191 (28.0%)
Subtype-2: 242 (10.5%) 1682 (72.7%) 0 (0.0%) 389 (16.8%)
Subtype-1: 732 (71.8%) 212 (20.8%) 36 (3.5%) 40 (3.9%)
Subtype-1 Subtype-2 Subtype-3 Subtype-4
Last Follow-up Subtype
Count
1600 1200 800 400 0
Healthy cases during follow-ups
Baseline Subtype
Subtype-4: 66 (4.6%) 95 (6.7%) 114 (8.0%) 1149 (80.7%)
Subtype-3: 37 (5.7%) 3 (0.5%) 423 (65.3%) 185 (28.5%)
Subtype-2: 230 (10.6%) 1580 (72.5%) 0 (0.0%) 370 (17.0%)
Subtype-1: 684 (71.6%) 200 (20.9%) 33 (3.5%) 38 (4.0%)
Subtype-1 Subtype-2 Subtype-3 Subtype-4
Last Follow-up Subtype
Count
1200 800 400 0
Cases with brain disorders during follow-ups
Baseline Subtype
Subtype-4: 2 (2.4%) 5 (6.1%) 10 (12.2%) 65 (79.3%)
Subtype-3: 0 (0.0%) 0 (0.0%) 29 (82.9%) 6 (17.1%)
Subtype-2: 12 (9.0%) 102 (76.7%) 0 (0.0%) 19 (14.3%)
Subtype-1: 48 (73.8%) 12 (18.5%) 3 (4.6%) 2 (3.1%)
Subtype-1 Subtype-2 Subtype-3 Subtype-4
Last Follow-up Subtype
Count
100 75 50 25 0
e. The baseline deviations of HCs at both baseline and follow-ups
Subcortical grey matter volume
1.0 0.5 0.0
Subtype-1 * Subtype-2 * Subtype-3 * Subtype-4 *
Overall-population norms Subtype-stratified norms
Overall-population norms Subtype-stratified norms
Overall-population norms Subtype-stratified norms
Overall-population norms Subtype-stratified norms
Cortical grey matter volume
1.0 0.5 0.0
Subtype-1 * Subtype-2 * Subtype-3 * Subtype-4 *
Overall-population norms Subtype-stratified norms
Overall-population norms Subtype-stratified norms
Overall-population norms Subtype-stratified norms
Overall-population norms Subtype-stratified norms
Mean cortical thickness
1.0 0.5 0.0
Subtype-1 * Subtype-2 * Subtype-3 * Subtype-4 *
Overall-population norms Subtype-stratified norms
Overall-population norms Subtype-stratified norms
Overall-population norms Subtype-stratified norms
Overall-population norms Subtype-stratified norms
Total surface area
1.0 0.5 0.0
Subtype-1 * Subtype-2 * Subtype-3 * Subtype-4 *
Overall-population norms Subtype-stratified norms
Overall-population norms Subtype-stratified norms
Overall-population norms Subtype-stratified norms
Overall-population norms Subtype-stratified norms

**Extended Data Figure 8 | Validation of normal brain subtypes and stratified normative references in UK Biobank, including longitudinal follow-up.**

a, Clustering of normal brain subtypes in UK Biobank: hierarchical-clustering heatmap of individualized structural deviations reproducing the four subtypes. b, Clinical characteristics of normal brain subtypes in UK Biobank: white matter volume and ventricular volume (centiles), cognitive performance measures, household income and wellbeing/satisfaction measures, with FDR-corrected pairwise comparisons. c, Subtype assignment distribution in cases with brain disorders in UK Biobank (nine ICD-10-defined categories). d, Follow-up subtype assignment of cases with follow-up MRIs in UK Biobank: confusion matrices for all cases, for healthy cases during follow-up, and for cases with brain disorders during follow-up. e, Baseline deviations of HCs with both baseline and follow-up scans, by subtype and reference; asterisks, significant differences.
