## Extended data Figure 1 for "Brain Structural Phenotype-based Stratified Normative Modeling for Individualized Brain Assessment"

### Primary dataset

#### HC data distribution across lifespan

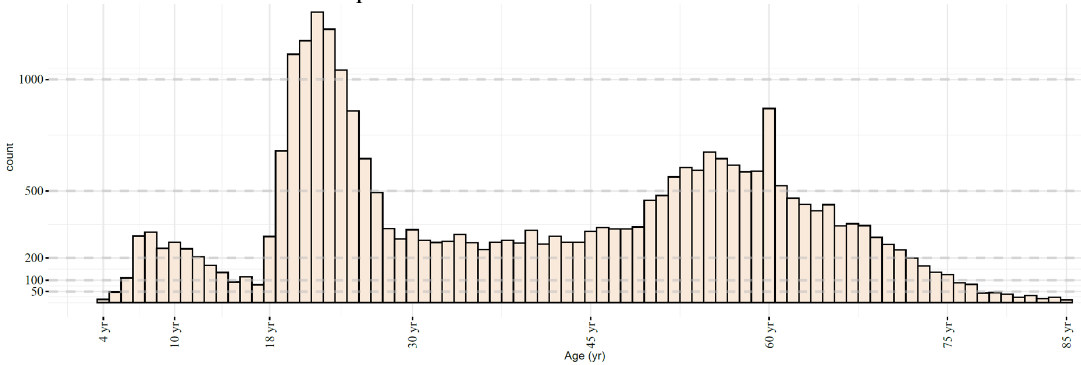


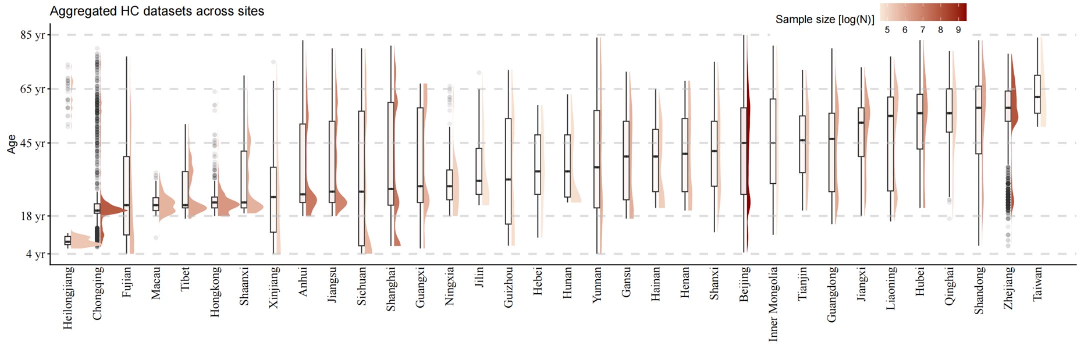


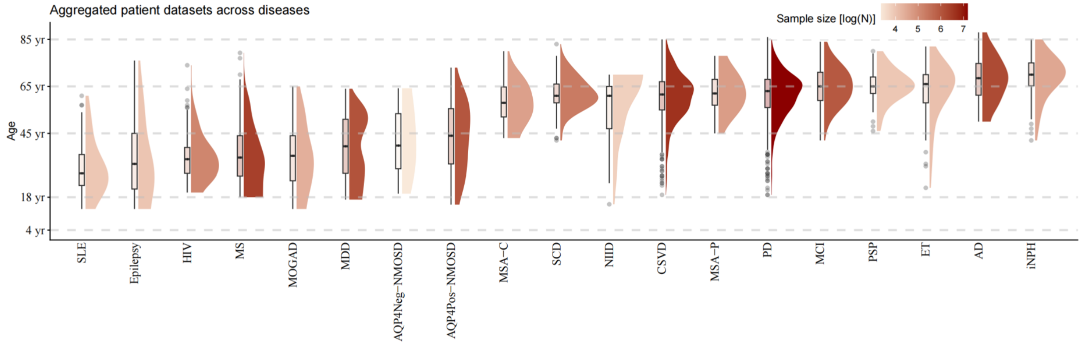


### Prospective dataset

#### HC data distribution across lifespan

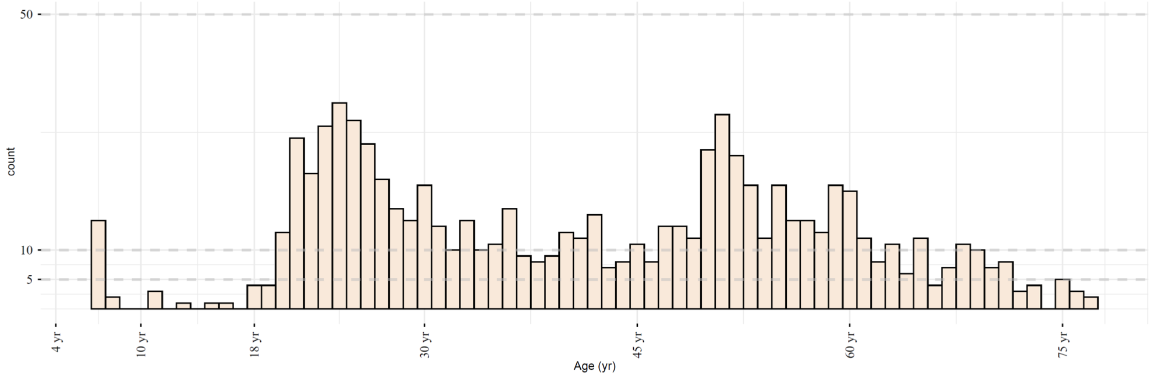


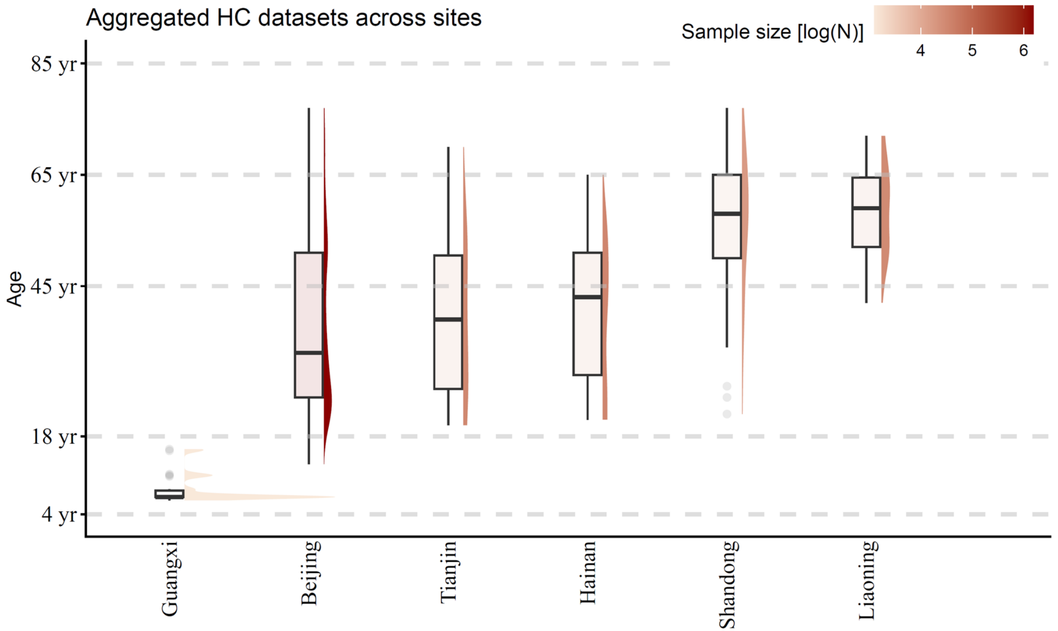


### UK Biobank dataset

#### HC data distribution across lifespan

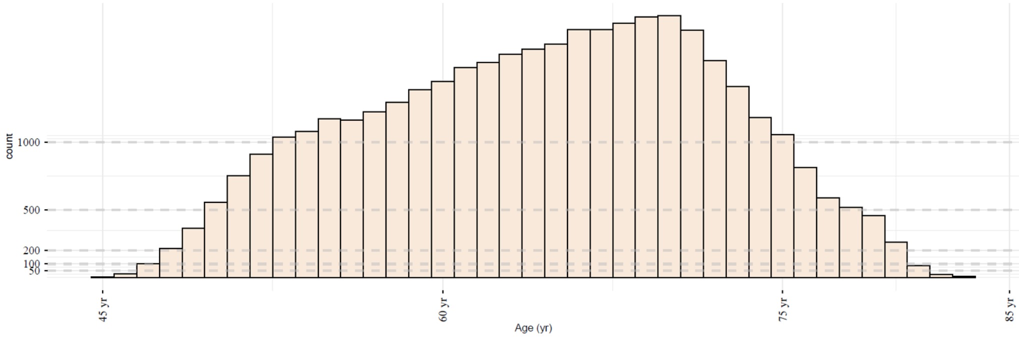


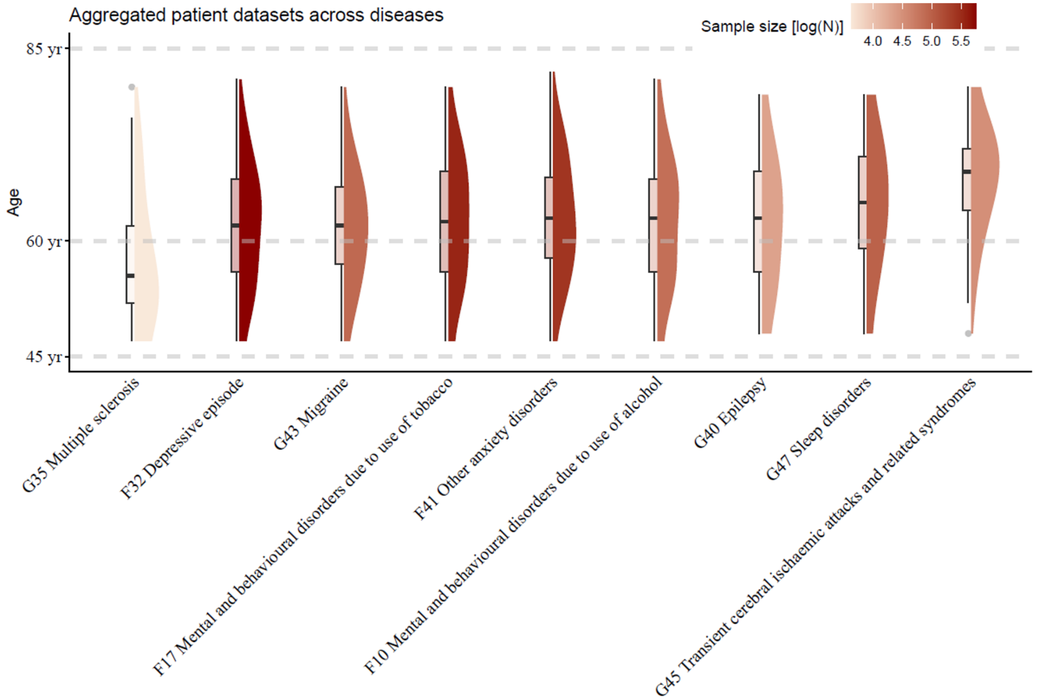
