## Extended data Figure 2 for "Brain Structural Phenotype-based Stratified Normative Modeling for Individualized Brain Assessment"

a. Comparison analysis of clustering by different strategies (clustering heatmap, confusion matrix and structural features of the clusters)

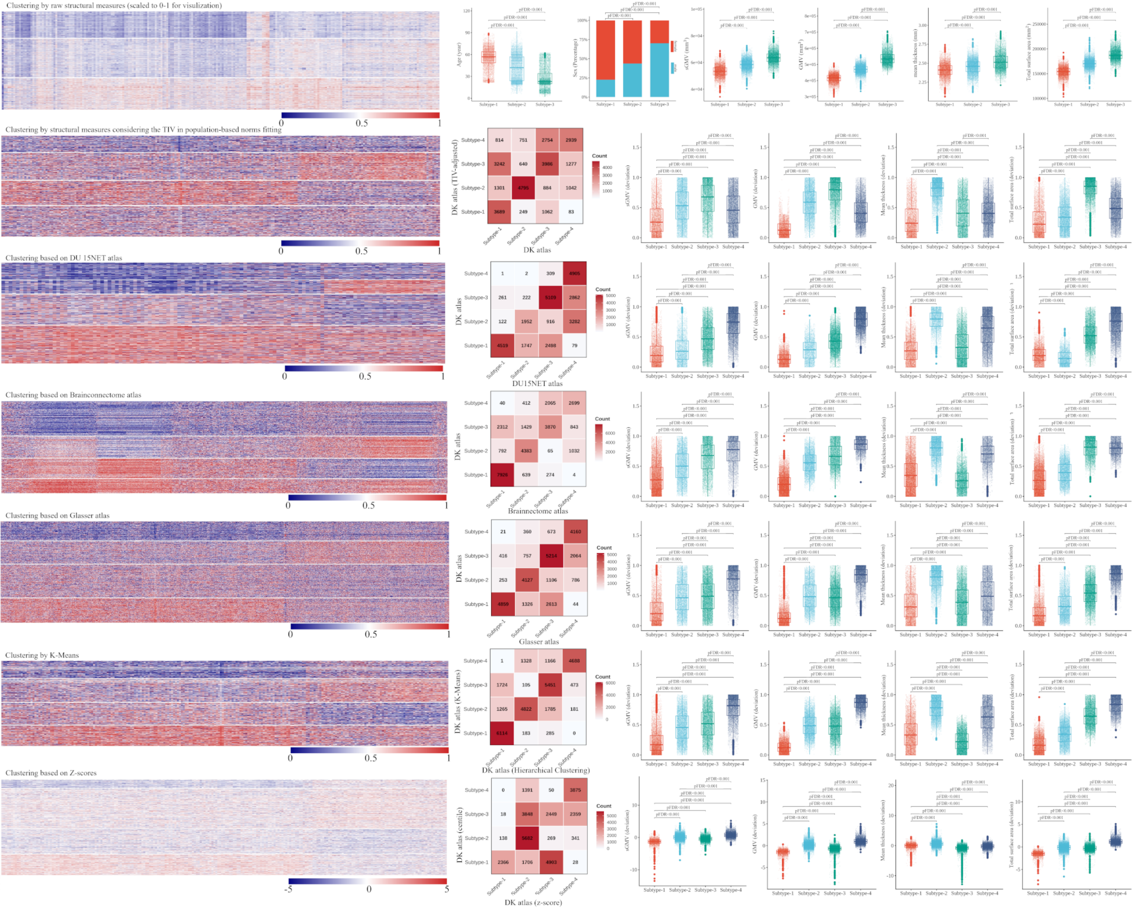


b. Other structural and clinical characteristics of the four subtypes)

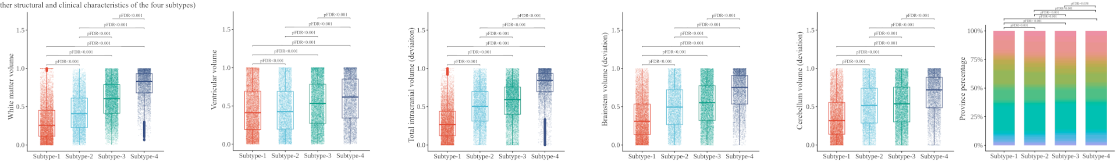
