## Extended data Figure 3 for "Brain Structural Phenotype-based Stratified Normative Modeling for Individualized Brain Assessment"

a. Global and regional brain structural metrics (centiles) of HC subtypes in prospective healthy cohort

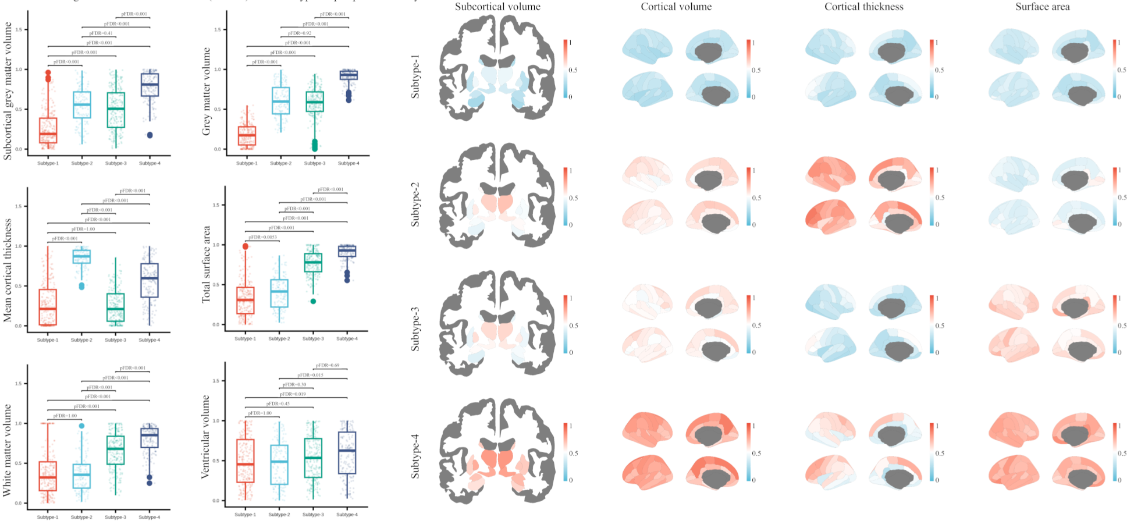



b. Clinical characteristics of HC subtypes in prospective healthy cohort

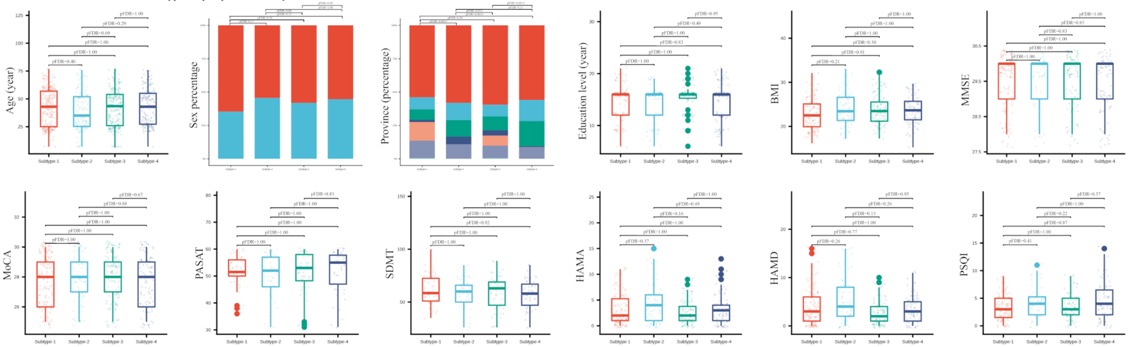



c. Global brain structural metrics of four subtypes by overall-population and subtype-specific normative references

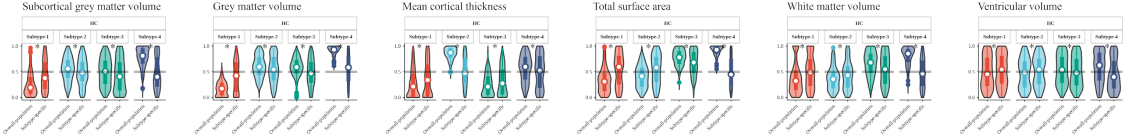
