## Extended data Figure 4 for "Brain Structural Phenotype-based Stratified Normative Modeling for Individualized Brain Assessment"

a. Overall-population normative references (Chinese population) updated by 29,571 healthy volunteers

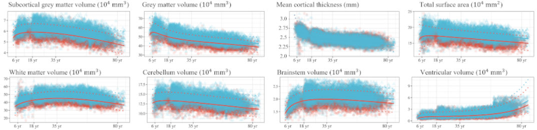


b. Available peak ages of regional structural measures in over-all population and cases in subtypes (color bar, years)

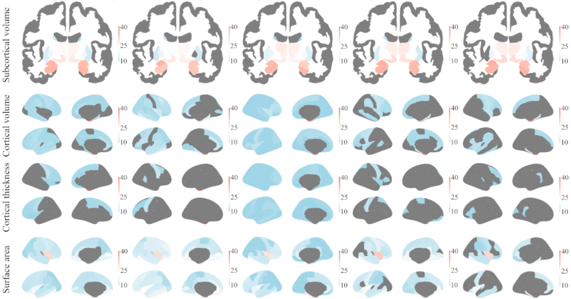


c. Subtype-stratified normative references by TIV quantiles (0.25,0.5.0.75) and randomly assignment (ratio, 1:1:1:1 for four subtypes )

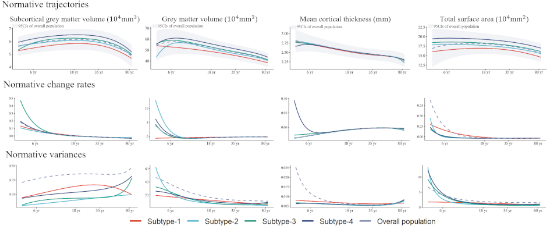


d. Subtype-stratified normative references by randomly assignment (ratio, 1:1:1:1 for four subtypes )

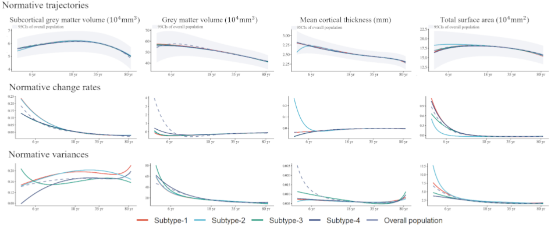
