## Supplementary figures and images for "Brain Structural Phenotype-based Stratified Normative Modeling for Individualized Brain Assessment"

### Extended data Figure 5

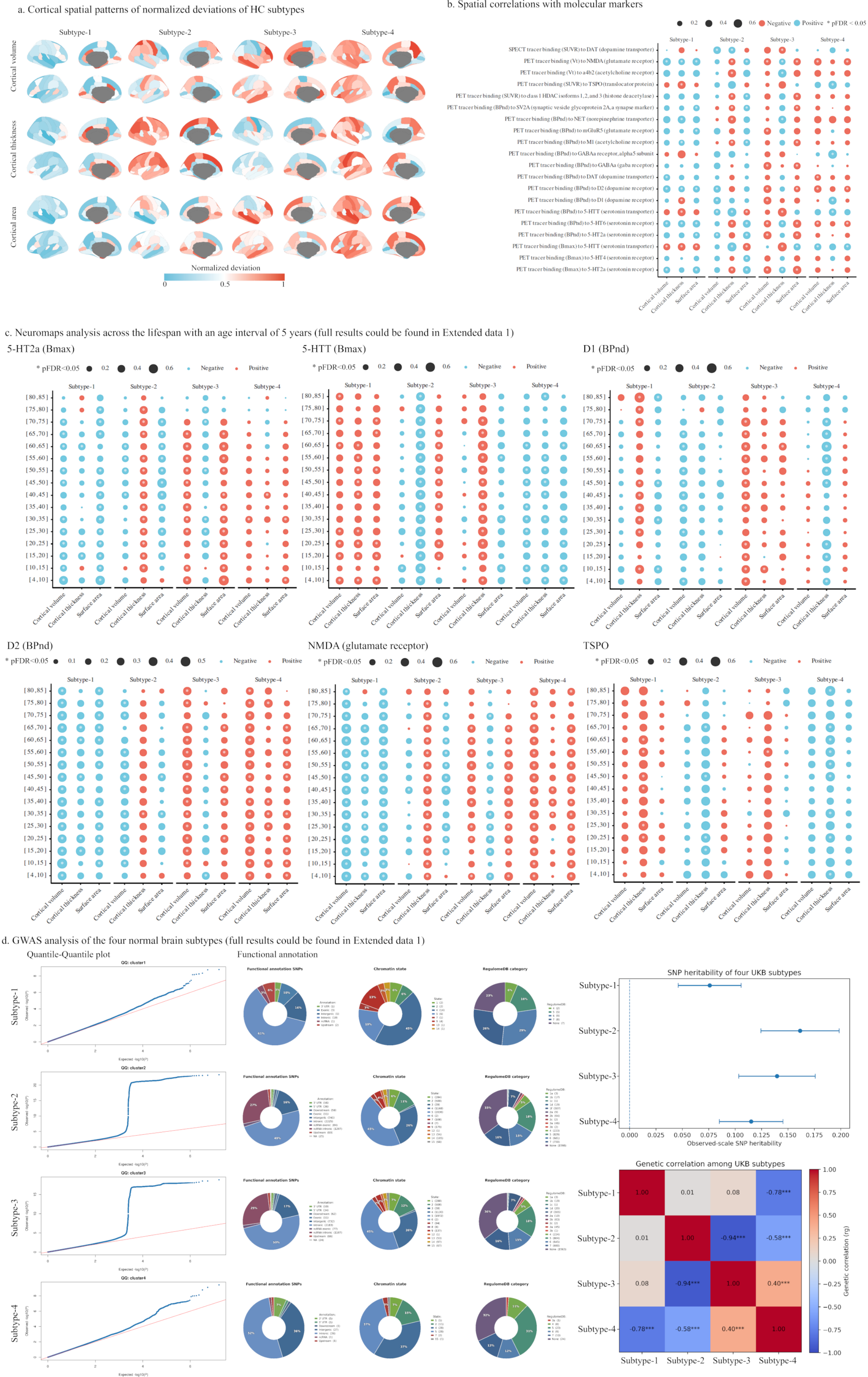

a. Cortical spatial patterns of normalized deviations of HC subtypes
Subtype-1 Subtype-2 Subtype-3 Subtype-4
Cortical volume
Cortical thickness
Cortical area
Normalized deviation
0 0.5 1

b. Spatial correlations with molecular markers
0.2 0.4 0.6 Negative Positive * pFDR < 0.05
Subtype-1 Subtype-2 Subtype-3 Subtype-4
SPECT tracer binding (SUVR) to DAT (dopamine transporter)
PET tracer binding (Vt) to NMDA (glutamate receptor)
PET tracer binding (Vt) to a4b2 (acetylcholine receptor)
PET tracer binding (SUVR) to TSPO (translocator protein)
PET tracer binding (SUVR) to class 1 HDAC isoforms 1, 2, and 3 (histone deacetylase)
PET tracer binding (BPnd) to SV2A (synaptic vesicle glycoprotein 2A, a synapse marker)
PET tracer binding (BPnd) to NET (norepinephrine transporter)
PET tracer binding (BPnd) to mGluR5 (glutamate receptor)
PET tracer binding (BPnd) to M1 (acetylcholine receptor)
PET tracer binding (BPnd) to GABAa receptor, alpha5 subunit
PET tracer binding (BPnd) to GABAa (gaba receptor)
PET tracer binding (BPnd) to DAT (dopamine transporter)
PET tracer binding (BPnd) to D2 (dopamine receptor)
PET tracer binding (BPnd) to D1 (dopamine receptor)
PET tracer binding (BPnd) to 5-HTT (serotonin transporter)
PET tracer binding (BPnd) to 5-HT6 (serotonin receptor)
PET tracer binding (BPnd) to 5-HT2a (serotonin receptor)
PET tracer binding (Bmax) to 5-HTT (serotonin transporter)
PET tracer binding (Bmax) to 5-HT4 (serotonin receptor)
PET tracer binding (Bmax) to 5-HT2a (serotonin receptor)
Cortical volume Cortical thickness Surface area Cortical volume Cortical thickness Surface area Cortical volume Cortical thickness Surface area Cortical volume Cortical thickness Surface area

c. Neuromaps analysis across the lifespan with an age interval of 5 years (full results could be found in Extended data 1)

5-HT2a (Bmax)
* pFDR<0.05 0.2 0.4 0.6 Negative Positive
Subtype-1 Subtype-2 Subtype-3 Subtype-4
[80,85] [75,80] [70,75] [65,70] [60,65] [55,60] [50,55] [45,50] [40,45] [35,40] [30,35] [25,30] [20,25] [15,20] [10,15] [4,10]
Cortical volume Cortical thickness Surface area Cortical volume Cortical thickness Surface area Cortical volume Cortical thickness Surface area Cortical volume Cortical thickness Surface area

5-HTT (Bmax)
* pFDR<0.05 0.2 0.4 0.6 Negative Positive
Subtype-1 Subtype-2 Subtype-3 Subtype-4
[80,85] [75,80] [70,75] [65,70] [60,65] [55,60] [50,55] [45,50] [40,45] [35,40] [30,35] [25,30] [20,25] [15,20] [10,15] [4,10]
Cortical volume Cortical thickness Surface area Cortical volume Cortical thickness Surface area Cortical volume Cortical thickness Surface area Cortical volume Cortical thickness Surface area

D1 (BPnd)
* pFDR<0.05 0.2 0.4 0.6 Negative Positive
Subtype-1 Subtype-2 Subtype-3 Subtype-4
[80,85] [75,80] [70,75] [65,70] [60,65] [55,60] [50,55] [45,50] [40,45] [35,40] [30,35] [25,30] [20,25] [15,20] [10,15] [4,10]
Cortical volume Cortical thickness Surface area Cortical volume Cortical thickness Surface area Cortical volume Cortical thickness Surface area Cortical volume Cortical thickness Surface area

D2 (BPnd)
* pFDR<0.05 0.1 0.2 0.3 0.4 0.5 Negative Positive
Subtype-1 Subtype-2 Subtype-3 Subtype-4
[80,85] [75,80] [70,75] [65,70] [60,65] [55,60] [50,55] [45,50] [40,45] [35,40] [30,35] [25,30] [20,25] [15,20] [10,15] [4,10]
Cortical volume Cortical thickness Surface area Cortical volume Cortical thickness Surface area Cortical volume Cortical thickness Surface area Cortical volume Cortical thickness Surface area

NMDA (glutamate receptor)
* pFDR<0.05 0.2 0.4 0.6 Negative Positive
Subtype-1 Subtype-2 Subtype-3 Subtype-4
[80,85] [75,80] [70,75] [65,70] [60,65] [55,60] [50,55] [45,50] [40,45] [35,40] [30,35] [25,30] [20,25] [15,20] [10,15] [4,10]
Cortical volume Cortical thickness Surface area Cortical volume Cortical thickness Surface area Cortical volume Cortical thickness Surface area Cortical volume Cortical thickness Surface area

TSPO
* pFDR<0.05 0.2 0.4 0.6 Negative Positive
Subtype-1 Subtype-2 Subtype-3 Subtype-4
[80,85] [75,80] [70,75] [65,70] [60,65] [55,60] [50,55] [45,50] [40,45] [35,40] [30,35] [25,30] [20,25] [15,20] [10,15] [4,10]
Cortical volume Cortical thickness Surface area Cortical volume Cortical thickness Surface area Cortical volume Cortical thickness Surface area Cortical volume Cortical thickness Surface area

d. GWAS analysis of the four normal brain subtypes (full results could be found in Extended data 1)
Quantile-Quantile plot
Functional annotation

Subtype-1
QQ: cluster1
Observed -log10(P)
0 2 4 6 8
Expected -log10(P)
0 2 4 6
Functional annotation SNPs
3% 10% 16% 61% 3% 6%
Annotation: 3' UTR (1), Exonic (3), Intergenic (5), Intronic (19), ncRNA (1), Upstream (2)
Chromatin state
6% 6% 45% 19% 3% 13% 3% 3%
State: 1 (2), 2 (2), 4 (14), 5 (6), 7 (1), 9 (4), 13 (1), 14 (1)
RegulomeDB category
6% 16% 29% 26% 23%
RegulomeDB: 4 (2), 5 (5), 6 (9), 7 (8), None (7)

Subtype-2
QQ: cluster2
Observed -log10(P)
0 5 10 15 20
Expected -log10(P)
0 2 4 6
Functional annotation SNPs
16% 49% 27%
Annotation: 3' UTR (56), 5' UTR (36), Downstream (59), Exonic (51), Intergenic (745), Intronic (2225), ncRNA exonic (84), ncRNA intronic (1207), Upstream (63), NA (25)
Chromatin state
6% 11% 26% 45% 2% 4% 2%
State: 1 (284), 2 (500), 3 (39), 4 (1168), 5 (2036), 6 (2), 7 (108), 8 (7), 9 (179), 12 (1), 13 (54), 14 (105), 15 (68)
RegulomeDB category
7% 5% 18% 15% 16% 35%
RegulomeDB: 1a (3), 1b (17), 1c (1), 1d (19), 1f (307), 2a (9), 2b (64), 2c (2), 3a (46), 3b (2), 4 (223), 5 (829), 6 (681), 7 (750), None (1598)

Subtype-3
QQ: cluster3
Observed -log10(P)
0 5 10 15
Expected -log10(P)
0 2 4 6
Functional annotation SNPs
17% 50% 25%
Annotation: 3' UTR (59), 5' UTR (34), Downstream (62), Exonic (51), Intergenic (732), Intronic (2183), ncRNA exonic (77), ncRNA intronic (1107), Upstream (66), NA (24)
Chromatin state
7% 12% 26% 45% 2% 3% 2%
State: 1 (288), 2 (508), 3 (38), 4 (1130), 5 (1972), 6 (2), 7 (94), 8 (8), 9 (137), 12 (1), 13 (53), 14 (97), 15 (67)
RegulomeDB category
7% 5% 18% 15% 16% 36%
RegulomeDB: 1a (3), 1b (19), 1c (1), 1d (20), 1f (305), 2a (10), 2b (63), 2c (2), 3a (45), 3b (1), 4 (224), 5 (804), 6 (645), 7 (690), None (1563)

Subtype-4
QQ: cluster4
Observed -log10(P)
0 2 4 6 8
Expected -log10(P)
0 2 4 6
Functional annotation SNPs
7% 36% 52%
Annotation: 3' UTR (5), 5' UTR (1), Downstream (1), Intergenic (27), Intronic (39), ncRNA (1), Upstream (1)
Chromatin state
7% 15% 37% 37% 3%
State: 1 (5), 2 (11), 4 (28), 5 (28), 7 (2), 15 (1)
RegulomeDB category
11% 31% 12% 13% 32%
RegulomeDB: 3a (1), 4 (8), 5 (23), 6 (9), 7 (10), None (24)

SNP heritability of four UKB subtypes
Subtype-1
Subtype-2
Subtype-3
Subtype-4
0.000 0.025 0.050 0.075 0.100 0.125 0.150 0.175 0.200
Observed-scale SNP heritability

Genetic correlation among UKB subtypes
Subtype-1 1.00 0.01 0.08 -0.78***
Subtype-2 0.01 1.00 -0.94*** -0.58***
Subtype-3 0.08 -0.94*** 1.00 0.40***
Subtype-4 -0.78*** -0.58*** 0.40*** 1.00
Subtype-1 Subtype-2 Subtype-3 Subtype-4
1.00 0.75 0.50 0.25 0.00 −0.25 −0.50 −0.75 −1.00
Genetic correlation (rg)

### Extended data Figure 6

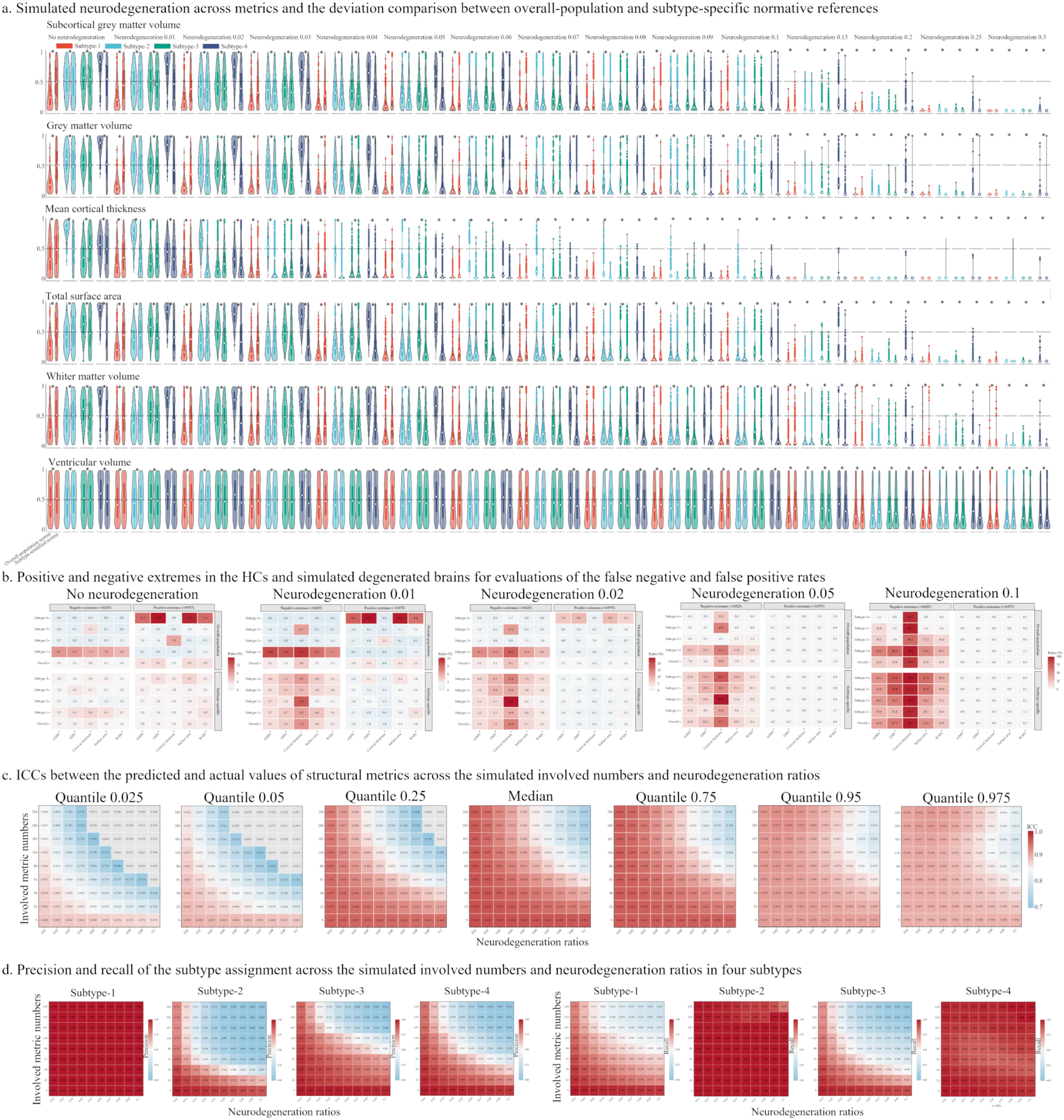

a. Simulated neurodegeneration across metrics and the deviation comparison between overall-population and subtype-specific normative references
Subcortical grey matter volume
No neurodegeneration
Neurodegeneration 0.01
Neurodegeneration 0.02
Neurodegeneration 0.03
Neurodegeneration 0.04
Neurodegeneration 0.05
Neurodegeneration 0.06
Neurodegeneration 0.07
Neurodegeneration 0.08
Neurodegeneration 0.09
Neurodegeneration 0.1
Neurodegeneration 0.15
Neurodegeneration 0.2
Neurodegeneration 0.25
Neurodegeneration 0.3
Subtype-1
Subtype-2
Subtype-3
Subtype-4
1
0.5
0
Grey matter volume
1
0.5
0
Mean cortical thickness
1
0.5
0
Total surface area
1
0.5
0
Whiter matter volume
1
0.5
0
Ventricular volume
1
0.5
0
Overall-population norms
Subtype-stratified norms
b. Positive and negative extremes in the HCs and simulated degenerated brains for evaluations of the false negative and false positive rates
No neurodegeneration
Negative extremes (<0.025)
Positive extremes (>0.975)
Overall-population
Subtype-specific
Subtype-4
Subtype-3
Subtype-2
Subtype-1
Overall
sGMV
GMV
Cortical thickness
Surface area
WMV
Ratio (%)
12
8
4
0
Neurodegeneration 0.01
Negative extremes (<0.025)
Positive extremes (>0.975)
Overall-population
Subtype-specific
Subtype-4
Subtype-3
Subtype-2
Subtype-1
Overall
sGMV
GMV
Cortical thickness
Surface area
WMV
Ratio (%)
12
9
6
3
0
Neurodegeneration 0.02
Negative extremes (<0.025)
Positive extremes (>0.975)
Overall-population
Subtype-specific
Subtype-4
Subtype-3
Subtype-2
Subtype-1
Overall
sGMV
GMV
Cortical thickness
Surface area
WMV
Ratio (%)
20
15
10
5
0
Neurodegeneration 0.05
Negative extremes (<0.025)
Positive extremes (>0.975)
Overall-population
Subtype-specific
Subtype-4
Subtype-3
Subtype-2
Subtype-1
Overall
sGMV
GMV
Cortical thickness
Surface area
WMV
Neurodegeneration 0.1
Negative extremes (<0.025)
Positive extremes (>0.975)
Overall-population
Subtype-specific
Subtype-4
Subtype-3
Subtype-2
Subtype-1
Overall
sGMV
GMV
Cortical thickness
Surface area
WMV
Ratio (%)
100
75
50
25
0
c. ICCs between the predicted and actual values of structural metrics across the simulated involved numbers and neurodegeneration ratios
Quantile 0.025
Quantile 0.05
Quantile 0.25
Median
Quantile 0.75
Quantile 0.95
Quantile 0.975
Involved metric numbers
228
220
187
118
88
51
39
22
5
0.01
0.02
0.03
0.04
0.05
0.06
0.07
0.08
0.09
0.1
Neurodegeneration ratios
ICC
1.0
0.9
0.8
0.7
d. Precision and recall of the subtype assignment across the simulated involved numbers and neurodegeneration ratios in four subtypes
Involved metric numbers
Subtype-1
Subtype-2
Subtype-3
Subtype-4
228
220
187
118
88
51
39
22
5
0.01
0.02
0.03
0.04
0.05
0.06
0.07
0.08
0.09
0.1
Precision
1.00
0.75
0.50
0.25
0.00
Neurodegeneration ratios
Involved metric numbers
Subtype-1
Subtype-2
Subtype-3
Subtype-4
228
220
187
118
88
51
39
22
5
0.01
0.02
0.03
0.04
0.05
0.06
0.07
0.08
0.09
0.1
Recall
1.00
0.75
0.50
0.25
0.00
n ratio
Neurodegeneration ratios
