## Extended data Figure 7 for "Brain Structural Phenotype-based Stratified Normative Modeling for Individualized Brain Assessment"

a. Deviation by overall-population and subtype-specific normative references across brain disorders

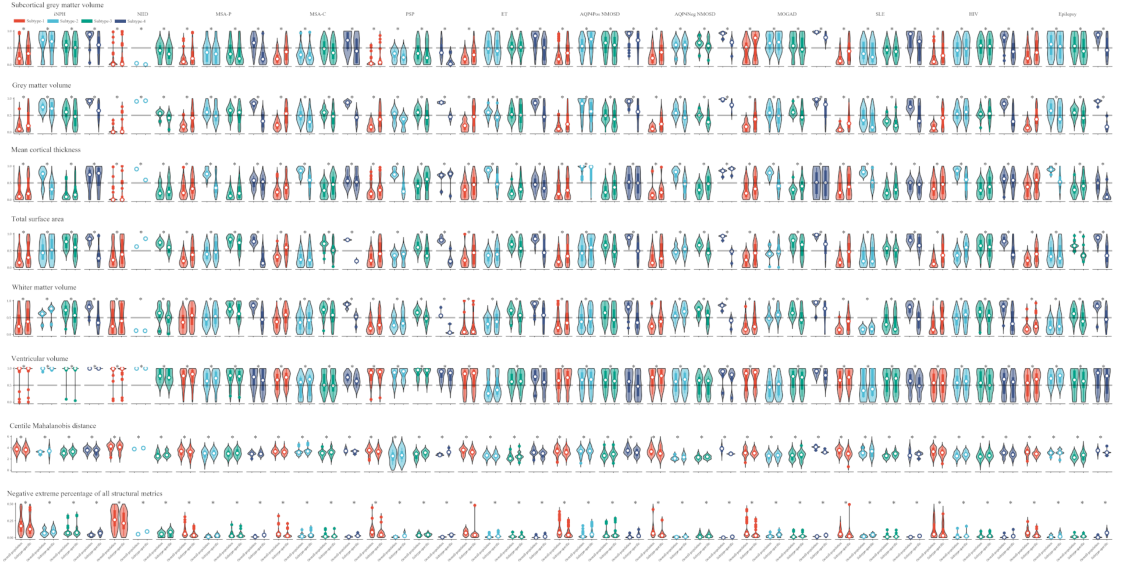


b. Subtype assignment distribution across brain disorders

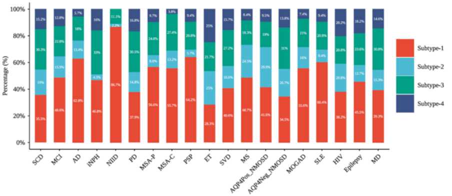


c. Subtype assignment consistence between baseline and follow-up MRIs

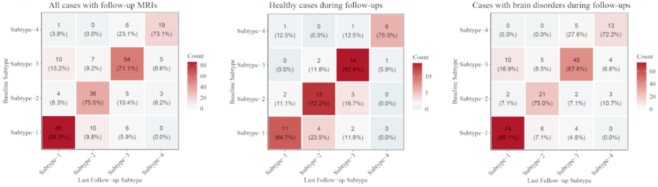


d. Log-rank test was adopted for additional risk-stratified analyses in MS and AQP4Pos-NMOSD for all available cases

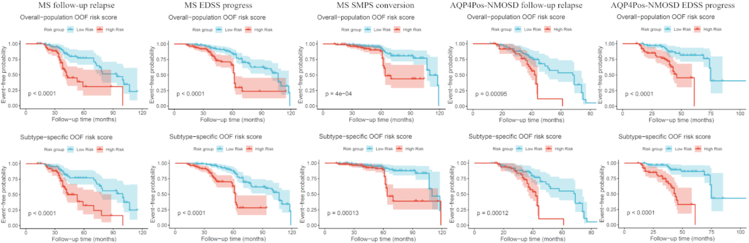
