## Extended data Figure 8 for "Brain Structural Phenotype-based Stratified Normative Modeling for Individualized Brain Assessment"

a. Clustering of normal brain subtypes in UK Biobank

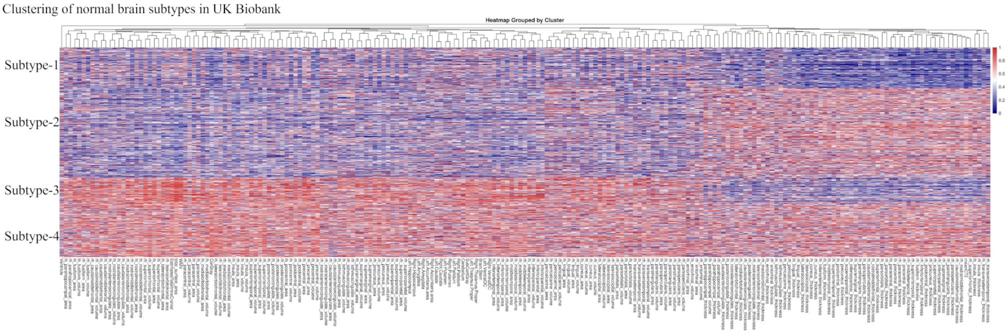


b. Clinical characteristics of normal brain subtypes in UK Biobank

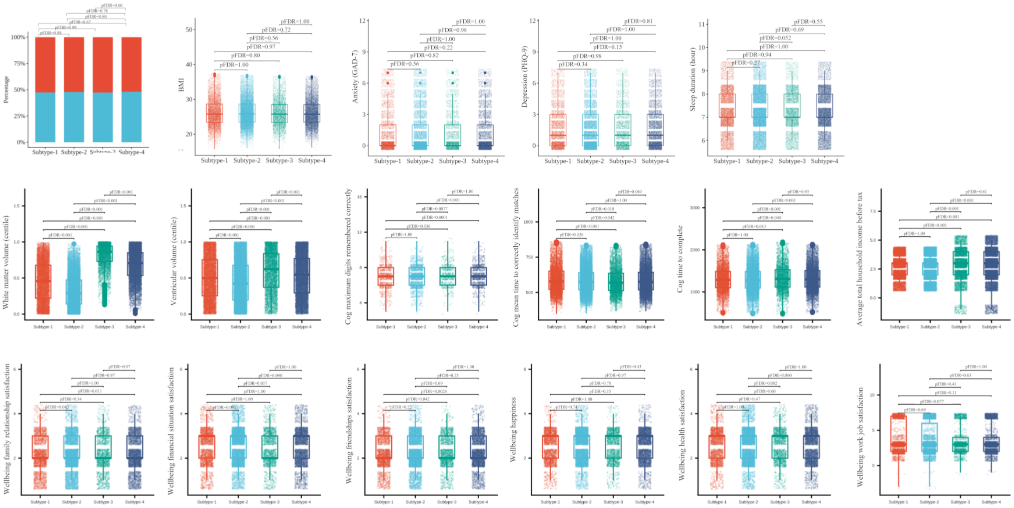


c. Subtype assignment distribution in cases with brain disorders in UK Biobak

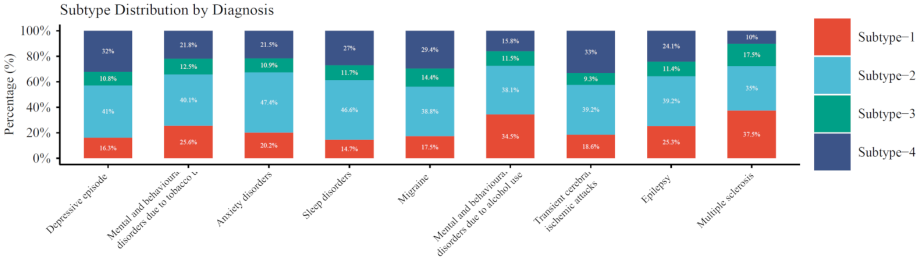


d. Follow-up subtypes assignment of cases with follow-up MRIs in UK Biobank

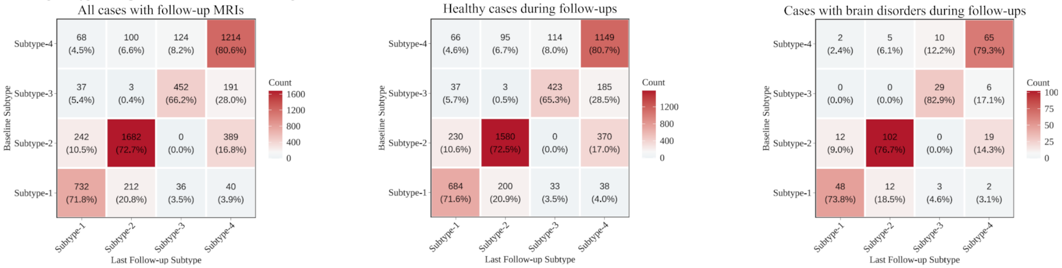


e. The baseline deviations of HCs at both baseline and follow-ups

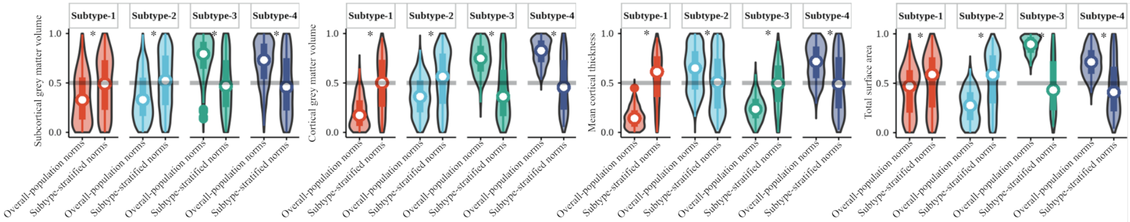
